# Fine-Tuned Language Models Predicting Acute Kidney Injury from Structured Data

**DOI:** 10.64898/2026.12.03.26369609

**Authors:** Benedikt Marahrens, Johanna Dettenborn, Wajima Safi, Oliver Ritter, Daniel Patschan, Stefan Erfurt

**Affiliations:** University Clinics Brandenburg, Internal Medicine 1, Brandenburg, Germany

**Keywords:** acute kidney injury, class imbalance, large language model, machine learning, risk prediction, simulation

## Abstract

**Introduction:** Small language models running on local hardware could enable privacy-preserving prediction of acute kidney injury (AKI). How they perform in predicting binary clinical outcomes is unclear.

**Methods:** We fine-tuned TinyLlama-1.1B, Qwen2.5-1.5B and SmolLM2-1.7B to answer “yes” or “no” for AKI from structured data in a hospital cohort (n=300; AKI 10.7%) and an intensive care cohort (MIMIC-III, MIMIC-IV, eICU-CRD; prediction 24 hours after admission; KDIGO creatinine criteria to day 7; 10 000-patient sample and full cohort of 140 759; AKI 16.7%). We compared the generated answer and the probability of “yes” with spline logistic regression, tuned XGBoost and random forest, and performed enrichment, cross-database and simulation analyses.

**Results:** In the full cohort, the probability of “yes” of all language models discriminated as well as tuned XGBoost (AUC 0.72, 95% CI 0.71–0.73, vs 0.72) and slightly better than spline logistic regression (0.70), with good calibration and similar net benefit. The generated answers were conservative (sensitivity 11–13%; positive predictive value 59–60%); a cut-off at the training event rate raised sensitivity to 60–61% (XGBoost 64%). With 1 338 training events, the models rarely or never answered “yes”, although their probabilities discriminated like the classical models. In simulations of up to 400 000 patients, the generated answers detected 1.9%–13.0% of cases.

**Conclusion:** Small local language models can learn AKI risk from structured data as well as established methods, but their yes/no answers default to the majority class. With the answer probability and an explicit, locally validated threshold, they can be used for risk prediction like other machine-learning models.

## Introduction

Acute kidney injury (AKI) affects about one in five hospitalized adults worldwide^1^ and more than half of patients treated in intensive care units (ICUs).^2^ It is associated with higher short-term mortality and with long-term chronic kidney disease (CKD), cardiovascular events and death.^3,4^ Because few treatments have proven effective once AKI has developed, prevention remains the most promising approach, and it starts with the reliable identification of patients at risk.^5,6^

Machine-learning models trained on structured electronic health record (EHR) data can predict AKI with moderate to good discrimination.^7–9^ Large language models (LLMs) add a new option: they can read clinical text directly, have shown substantial medical knowledge^10,11^ and are increasingly explored in critical care nephrology.^12^ A language model trained on the notes of an entire health system predicted readmission, mortality and other outcomes,^13^ and a recent multicentre LLM framework predicted AKI within 24 hours with high discrimination.^14^ These systems, however, depend on very large models and extensive computing resources. Sending patient data to external services raises data-protection concerns, which favours small open-weight models that run on local hardware.^15,16^

LLMs given clinical variables as text have predicted postoperative AKI about as well as conventional machine learning, but in case–control samples with 50% prevalence or as very large prompted models.^17,18^ How small fine-tuned models behave across training-set sizes and realistic prevalences is unknown. AKI is an imbalanced outcome (prevalence about 5%–30%), and a generative model answers with a word such as “yes” or “no” rather than a probability, so its implicit decision threshold is fixed unless the underlying token probabilities are read out. Serializing tabular data into text allows LLMs to be applied to structured EHR data,^19,20^ but systematic reviews have found no consistent advantage of flexible machine-learning methods over logistic regression for clinical prediction.^21^

We therefore evaluated three small, locally deployable LLMs fine-tuned with low-rank adaptation (LoRA)^22^ for binary AKI prediction from structured data in two real-world cohorts spanning a more than 450-fold range of sample size and in a controlled simulation, and compared them with logistic regression, XGBoost and random forest on identical data splits. The study was designed as a methodological evaluation: we asked how training-set size and class imbalance affect the generated answers and the answer probabilities of such models, rather than whether they improve on established methods. We hypothesized that small LLMs would learn clinically useful AKI predictions only when the number of positive training examples was large, and that class imbalance combined with the binary answer format would drive failure.

## Methods

### Study design and reporting

This retrospective study compares fine-tuned small LLMs with classical machine-learning models for the prediction of AKI. It combines two real-world cohorts with a semi-synthetic simulation study (Figure 1). Reporting follows the TRIPOD+AI statement^23^ (checklist in the Supplementary Material). No study protocol was prepared, the study was not registered, and there was no patient or public involvement. All model training and inference were performed on a single local workstation with one 8-GB consumer graphics processing unit (GPU; NVIDIA GeForce RTX 5060 Laptop GPU; NVIDIA, Santa Clara, CA, USA); no patient data were sent to external services. The complete analysis code is publicly available (Data Sharing Statement).

**Figure 1:**
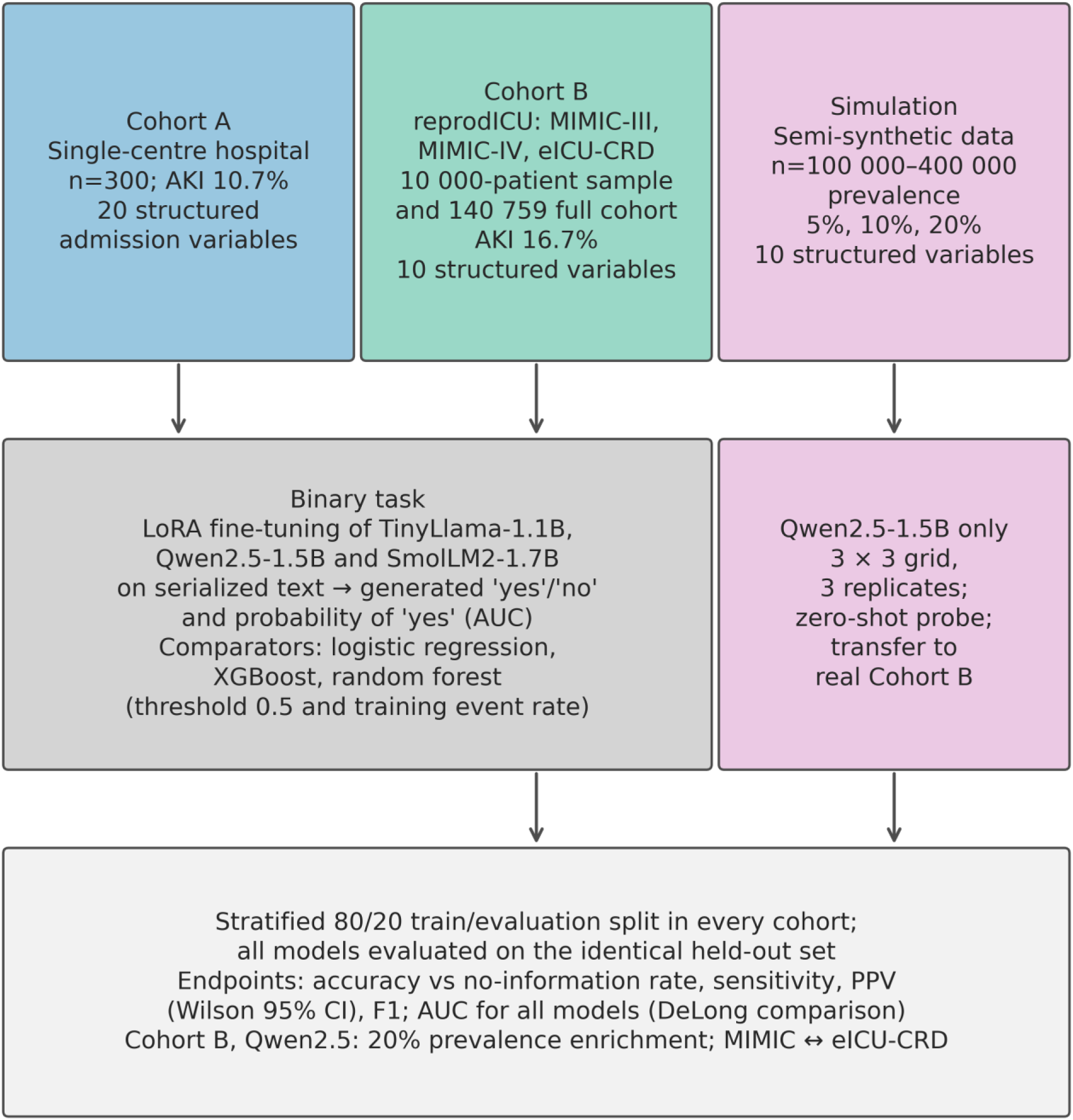
Study design. Two real-world cohorts and a semi-synthetic simulation were used to fine-tune three small language models for binary acute kidney injury (AKI) prediction from structured variables. In Cohort B, predictions were made 24 hours after ICU admission from the data of the first 24 hours. Logistic regression, XGBoost and random forest on identical predictors and splits served as comparators. Additional analyses with Qwen2.5-1.5B tested transfer from synthetic to real data, prevalence-enriched training and leave-one-database-out validation. AUC, area under the receiver operating characteristic curve; LoRA, low-rank adaptation; P(yes), probability of the answer “yes”; PPV, positive predictive value.

The study was conducted in accordance with the Declaration of Helsinki. The use of Cohort A data was approved by the ethics committee of the county of Brandenburg, Germany (approval number 2026-16-BO-ff, 15 May 2026). Patient consent was waived because of the retrospective design. MIMIC-III, MIMIC-IV, eICU-CRD and NWICU are de-identified databases whose collection and sharing were approved by the institutional review boards of the contributing institutions with a waiver of informed consent; access required PhysioNet credentialing and a signed data use agreement. Sex was used as recorded in the health records (female or male); gender identity was not recorded.

### Cohort A: single-centre hospital cohort

Cohort A comprised 300 adults admitted through the emergency department to University Clinics Brandenburg between 1st and 27th January 2024. AKI was defined by the KDIGO serum creatinine criteria (any stage) during the hospital stay;^24^ urine output was not used. The baseline was the first serum creatinine of the stay, in most patients measured in the emergency department; patients with CKD stage 5, AKI at arrival, no assessable creatinine course (for example, a stay shorter than 48 hours) or no emergency department visit were excluded (Supplementary Figure S1a). Each patient was classified individually by one physician of the study team, who reviewed the creatinine course and was not blinded to the predictors. We used 20 routinely recorded admission variables: age, sex, height, weight, blood pressure, heart rate, oxygen saturation, respiratory rate, heart failure, CKD, hypertension and diabetes status, blood gas values, hemoglobin, C-reactive protein and estimated glomerular filtration rate (eGFR) calculated with the 2021 CKD-EPI creatinine equation.^25^ Missingness is shown in Table 1. For the LLMs, missing values were written as “not available”; the comparator models used training-set median imputation with missing-value indicators.

**Table 1:**
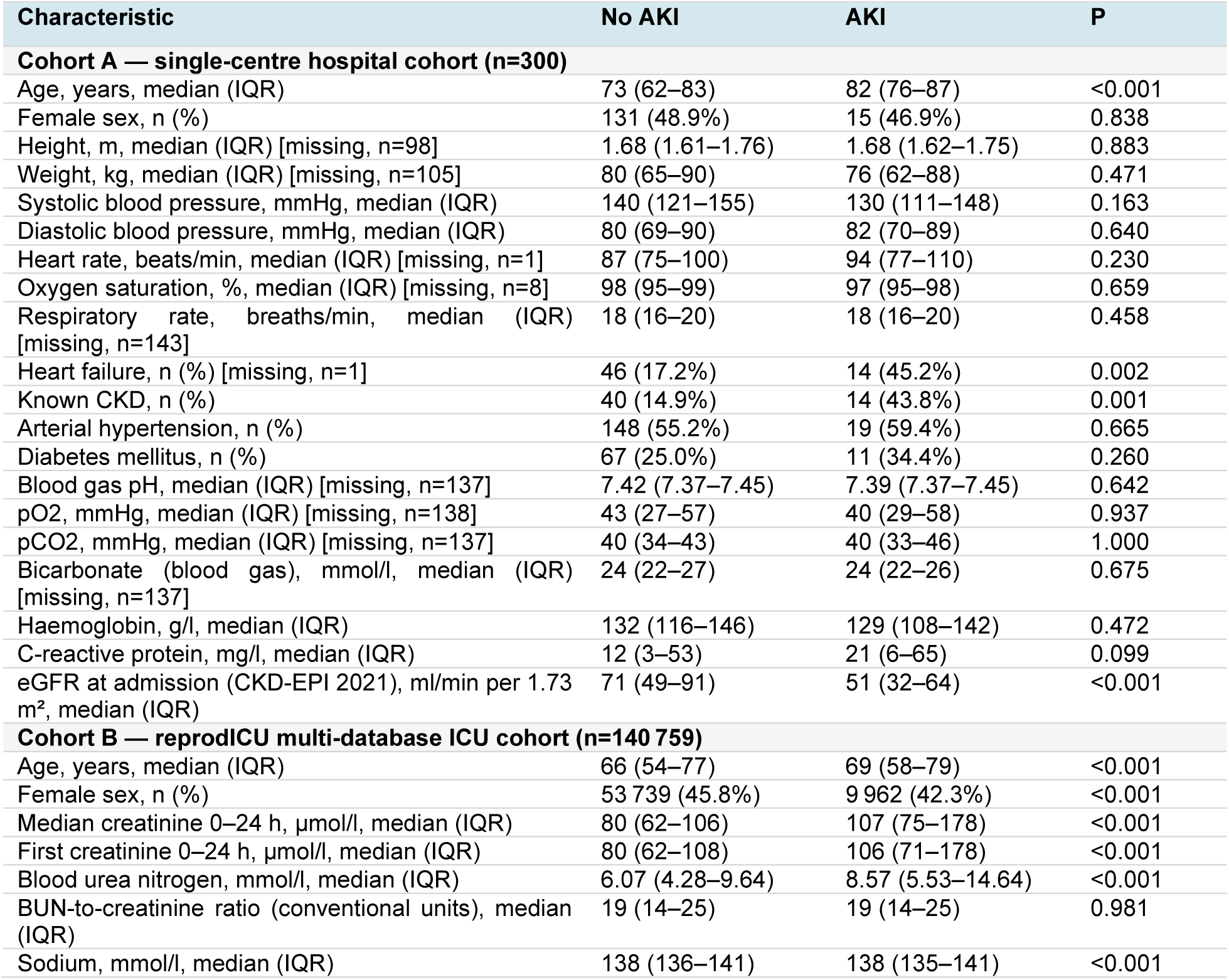
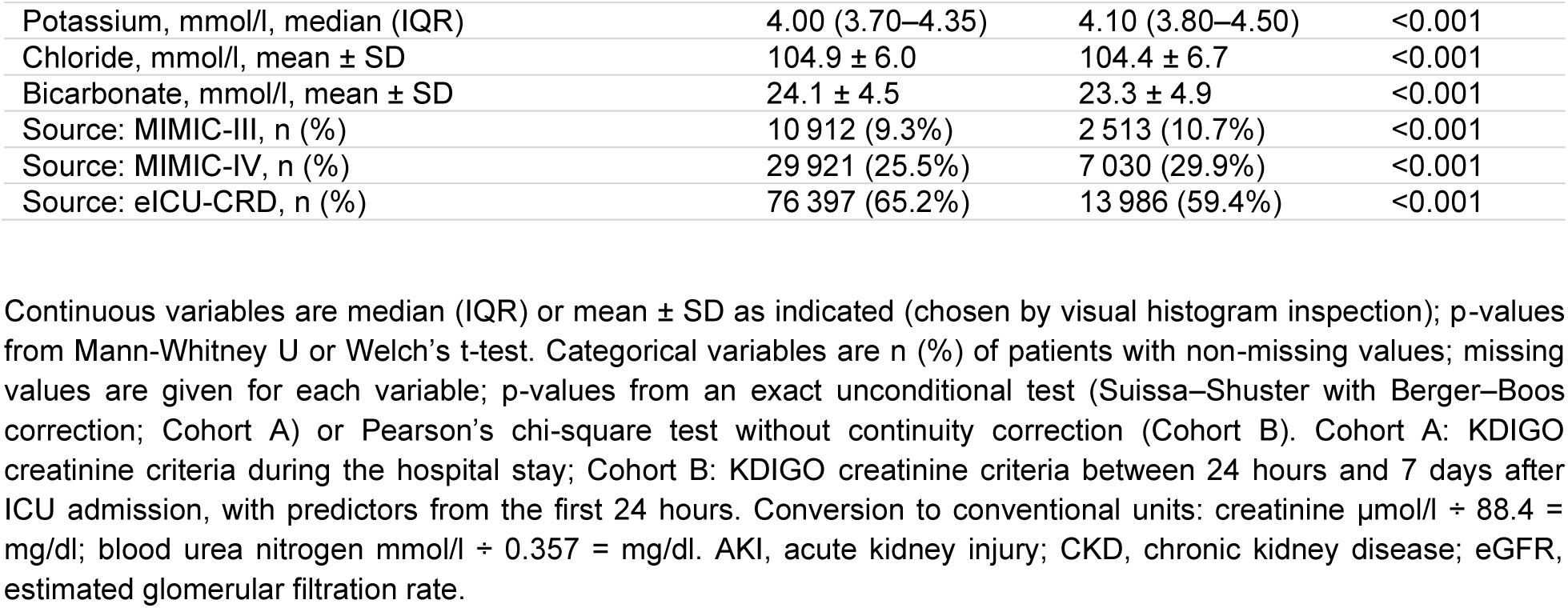
Baseline characteristics by AKI status in the two cohorts.

### Cohort B: multi-database ICU cohort harmonised with reprodICU

We used the reprodICU pipeline,^26^ which maps international ICU databases to a common schema, and applied it to MIMIC-III v1.4,^27,28^ MIMIC-IV v3.1,^29,30^ the eICU Collaborative Research Database v2.0^31,32^ and the Northwestern ICU database (NWICU) v0.1.0,^33^ yielding 385 461 ICU stays. Predictions were made at a landmark 24 hours after ICU admission, using data from the first 24 hours only. The reference creatinine was the lowest serum creatinine within these 24 hours. AKI was defined by the KDIGO creatinine criteria^24^ between the landmark and day 7 of the ICU stay: any serum creatinine ≥1.5 times the reference or a rise of ≥26.5 µmol/l (0.3 mg/dl) above the lowest value within the preceding 48 hours; urine output was not used. We excluded, in this order, NWICU (bicarbonate not mapped), MIMIC-III stays recorded with the MetaVision system (2008–2012; same hospital and period as MIMIC-IV), age <18 or >100 years, CKD stage 5 or end-stage kidney disease (ICD-9 585.6, ICD-10 N18.6), a missing predictor in the first 24 hours, no serum creatinine after the landmark, AKI criteria already met within the first 24 hours, and implausible creatinine values (≤8.8 or >1326 µmol/l [≤0.1 or >15 mg/dl]). We then kept the first eligible ICU stay of each patient, so that no patient contributed to both training and evaluation data. The final cohort comprised 140 759 patients (13 425 MIMIC-III [admissions 2001–2008], 36 951 MIMIC-IV [2008–2022], 90 383 eICU-CRD [2014–2015; 208 US hospitals]; participant flow in Supplementary Figure S1b). We analyzed a stratified random sample of 10 000 patients and, separately, the full cohort.

The ten predictors, routinely available in all databases and all from the first 24 hours of the ICU stay, were age, sex, median and first serum creatinine, median blood urea nitrogen (BUN), BUN-to-creatinine ratio, and median sodium, potassium, chloride and bicarbonate. In both cohorts, predictors were serialized into English text using the TabLLM text template,^19^ with laboratory values in conventional units (example in the Supplementary Methods), followed by the question “Does this patient develop acute kidney injury during this hospitalization? Yes or no?” (identical in both cohorts, although the Cohort B outcome window ended on day 7). Treatments were not considered as predictors.

### Language models and fine-tuning

We used three instruction-tuned open-weight models small enough for consumer hardware: TinyLlama-1.1B-Chat-v1.0, Qwen2.5-1.5B-Instruct and SmolLM2-1.7B-Instruct. Each was fine-tuned as a causal language model with LoRA adapters^22^ (rank 16, α=32, dropout 0.05, applied to the query and value projections) for three epochs in 16-bit floating point. The training loss was computed only on the answer tokens (“yes” or “no” followed by the end-of-sequence token); prompt tokens were masked. The learning rate was 3×10^−4^ in Cohort A and 2×10^−4^ in Cohort B, with effective batch sizes of 16 and 32, respectively. In Cohort A, which had only 26 positive training examples, positive cases were duplicated five-fold in the training set; TinyLlama was additionally trained without oversampling. No oversampling was used in Cohort B. All runs used random seed 42; in the full Cohort B, Qwen2.5 was retrained with seeds 43 and 44 to estimate run-to-run variation.

At evaluation, each model generated up to three tokens by greedy (deterministic) decoding; answers containing “yes” were classified as AKI. We also recorded the probability of “yes” at the first answer token, normalized over the tokens “yes” and “no” [P(yes)], as a continuous score for receiver operating characteristic analysis. We report the final adapters after three epochs, without checkpoint selection.

### Comparator models

Three classical models were fitted on the same training sets and predictors as the LLMs and evaluated on the identical held-out sets. In Cohort B, logistic regression was prespecified with log-transformed creatinine, BUN and BUN-to-creatinine ratio and cubic B-splines with four knots at quantiles for all continuous predictors (L2 penalty), and the hyperparameters of XGBoost and random forest were tuned by randomized search with three-fold cross-validation on the training set only (Supplementary Methods); the untuned models are reported in Supplementary Table S1. Because of the small sample, Cohort A used logistic regression with linear terms and the fixed settings of the untuned models (XGBoost: 200 trees, maximum depth 4, learning rate 0.1; random forest: 300 trees, maximum depth 8), as did the simulation.

### Controlled simulation

To separate the effects of sample size, prevalence and data structure, we generated semi-synthetic cohorts following published guidance on simulation studies.^34^ All parameters were estimated on the training set of Cohort B (Supplementary Methods). Predictors were drawn from a Gaussian copula with log-normal creatinine and BUN, and outcomes from a logistic model with the estimated main effects and six significant pairwise interactions, three random site effects (SD 0.35 on the logit scale) and an intercept calibrated to the target prevalence. Synthetic patients were written as text with the Cohort B template. The full factorial grid comprised three sample sizes (100 000, 200 000 and 400 000) and three prevalences (5%, 10% and 20%), with three replicates per cell, each with new data and a new split. Because of computing constraints, only Qwen2.5-1.5B was trained on synthetic data; the classical models were fitted on the same splits. To test whether pre-training knowledge affected the results, we also queried the untuned Qwen2.5 base model on 2 000 real and 2 000 synthetic cases (zero-shot probe).

### Additional validation analyses

Three further analyses used Qwen2.5-1.5B with the Cohort B hyperparameters and the three classical models on identical data. First, models trained on the nine synthetic cohorts of the first replicate were applied to the real evaluation set of the full Cohort B. Second, the full Cohort B training set was enriched to 20% prevalence by keeping all 18 823 AKI events and a random sample of 75 292 patients without AKI. Third, models were trained on the training-split patients of MIMIC-III and MIMIC-IV, which originate from the same hospital in non-overlapping periods, or of the multicentre eICU-CRD, and evaluated on the evaluation-split patients of both (leave-one-database-out validation within one harmonized US data source, not external validation).

### Statistical analysis

No formal sample size calculation was performed; all eligible patients were included. Each cohort was split once into training (80%) and evaluation (20%) sets, stratified by AKI status (random seed 42); because Cohort B contains one ICU stay per patient, its split is at the patient level. Distributions were assessed by visual histogram inspection (Supplementary Figures S2 and S3), without normality tests: approximately symmetric variables with n≥100 (chloride and bicarbonate in Cohort B) are reported as mean ± SD (Welch’s t-test), all others as median (interquartile range, IQR; Mann-Whitney U test). Following published recommendations,^35^ categorical variables were compared with an exact unconditional test (Suissa–Shuster with Berger–Boos correction) in Cohort A and with Pearson’s chi-square test without continuity correction in Cohort B.

For binary predictions we report sensitivity, specificity, positive predictive value (PPV) and F1 score. 95% confidence intervals (CIs) for proportions were calculated with the Wilson method.^36^ Because accuracy is misleading for imbalanced outcomes,^37^ we compared accuracy with the no-information rate (the proportion of the majority class) using a one-sided exact binomial test and also report the area under the precision-recall curve (PR-AUC). For all models we report the area under the receiver operating characteristic curve (AUC) with a percentile bootstrap 95% CI (2 000 resamples); AUCs on the same patients were compared with the DeLong test.^38^ We applied two cut-offs to the continuous score of every model, both fixed on the training data before the evaluation data were seen: the event rate of the training data (after oversampling in Cohort A) and the Youden index (maximum of sensitivity + specificity − 1), chosen on the training-set P(yes) of the language models and on five-fold cross-validated training-set predictions of the classical models. In Cohort B, calibration was assessed with the Brier score, the calibration intercept and slope and decile calibration plots.^39^ P(yes) was recalibrated by Platt scaling (logistic regression on its logit) fitted on the training data. Clinical usefulness was assessed by decision curve analysis^40^ for threshold probabilities of 5%–50%. Performance in the full Cohort B was also assessed by sex and age group (<65 vs ≥65 years). Two-sided P < 0.05 was considered significant. Analyses used Python 3.10 with pandas, NumPy, SciPy, statsmodels, scikit-learn, XGBoost, PyTorch, Hugging Face Transformers and PEFT.

## Results

### Study cohorts

Table 1 describes the cohorts. Cohort A included 300 of 490 screened patients, of whom 32 (10.7%) developed AKI; the training set contained 26 and the evaluation set six events. Patients with AKI were older, had lower eGFR and more often had known CKD and heart failure; blood gas values and respiratory rate were missing in 46%–48% of patients. Cohort B included 140 759 patients (Supplementary Figure S1b), of whom 23 529 (16.7%) developed AKI between 24 hours and 7 days after ICU admission (median 44 hours after admission). After the landmark, patients had a median of 3 creatinine measurements (IQR 1–6). Patients who developed AKI were older and had higher creatinine and BUN and lower bicarbonate in the first 24 hours. Training and evaluation sets were similar (Supplementary Table S2).

### AKI prediction in the hospital cohort and the 10 000-patient sample

In Cohort A (evaluation set n=60, six AKI events), TinyLlama without oversampling answered “no” for every patient (Table 2; Figure 2). With five−fold oversampling, each language model detected four of six cases (TinyLlama 9, Qwen2.5 11 and SmolLM2 14 false positives), the same four patients in each case. Discrimination by P(yes) was moderate and highly uncertain (AUC 0.63–0.72), as was that of the classical models on the same variables (logistic regression 0.56, 95% CI 0.25–0.89; XGBoost 0.60; random forest 0.52). At 0.5, no classical model identified an AKI case; at the training event rate (0.11), logistic regression identified three of six (PPV 17.6%). With six events, cut−offs from the training data were unstable (Table 3).

**Table 2:** AKI prediction on the held-out evaluation sets.

| **Model** | **TP/FP/TN/FN** | **Accuracy % (NIR %)** | **P vs NIR** | **Sensitivity % (95% CI)** | **PPV % (95% CI)** | **F1 %** | **AUC (95% CI)** |
|---|---|---|---|---|---|---|---|
| **Cohort A — hospital (evaluation n=60; AKI=6; training events=26)** |  |  |  |  |  |  |  |
| TinyLlama-1.1B (no oversampling) | 0/0/54/6 | 90.0 (90.0) | 0.606 | 0.0 (0.0–39.0) | — (none positive) | 0.0 | 0.63 (0.29–0.92) |
| TinyLlama-1.1B | 4/9/45/2 | 81.7 (90.0) | 0.985 | 66.7 (30.0–90.3) | 30.8 (12.7–57.6) | 42.1 | 0.72 (0.42–0.95) |
| Qwen2.5-1.5B | 4/11/43/2 | 78.3 (90.0) | 0.998 | 66.7 (30.0–90.3) | 26.7 (10.9–52.0) | 38.1 | 0.65 (0.30–0.96) |
| SmolLM2-1.7B | 4/14/40/2 | 73.3 (90.0) | 1.000 | 66.7 (30.0–90.3) | 22.2 (9.0–45.2) | 33.3 | 0.69 (0.33–0.98) |
| Logistic regression (t=0.5) | 0/0/54/6 | 90.0 (90.0) | 0.606 | 0.0 (0.0–39.0) | — (none positive) | 0.0 | 0.56 (0.25–0.89) |
| Logistic regression (t=training event rate) | 3/14/40/3 | 71.7 (90.0) | 1.000 | 50.0 (18.8–81.2) | 17.6 (6.2–41.0) | 26.1 | 0.56 (0.25–0.89) |
| XGBoost (t=0.5) | 0/1/53/6 | 88.3 (90.0) | 0.752 | 0.0 (0.0–39.0) | 0.0 (0.0–79.3) | 0.0 | 0.60 (0.30–0.89) |
| XGBoost (t=training event rate) | 1/4/50/5 | 85.0 (90.0) | 0.927 | 16.7 (3.0–56.4) | 20.0 (3.6–62.4) | 18.2 | 0.60 (0.30–0.89) |
| Random forest (t=0.5) | 0/0/54/6 | 90.0 (90.0) | 0.606 | 0.0 (0.0–39.0) | — (none positive) | 0.0 | 0.52 (0.25–0.82) |
| Random forest (t=training event rate) | 2/23/31/4 | 55.0 (90.0) | 1.000 | 33.3 (9.7–70.0) | 8.0 (2.2–25.0) | 12.9 | 0.52 (0.25–0.82) |
| **Cohort B — 10 000-patient sample (evaluation n=2 000; AKI=334; training events=1 338)** |  |  |  |  |  |  |  |
| TinyLlama-1.1B | 0/0/1666/334 | 83.3 (83.3) | 0.515 | 0.0 (0.0–1.1) | — (none positive) | 0.0 | 0.718 (0.687–0.747) |
| Qwen2.5-1.5B | 14/8/1658/320 | 83.6 (83.3) | 0.373 | 4.2 (2.5–6.9) | 63.6 (43.0–80.3) | 7.9 | 0.711 (0.679–0.744) |
| SmolLM2-1.7B | 0/0/1666/334 | 83.3 (83.3) | 0.515 | 0.0 (0.0–1.1) | — (none positive) | 0.0 | 0.684 (0.651–0.715) |
| Logistic regression (t=0.5) | 25/26/1640/309 | 83.2 (83.3) | 0.538 | 7.5 (5.1–10.8) | 49.0 (35.9–62.3) | 13.0 | 0.708 (0.676–0.738) |
| Logistic regression (t=training event rate) | 207/502/1164/127 | 68.5 (83.3) | 1.000 | 62.0 (56.7–67.0) | 29.2 (26.0–32.6) | 39.7 | 0.708 (0.676–0.738) |
| XGBoost (t=0.5) | 25/22/1644/309 | 83.5 (83.3) | 0.443 | 7.5 (5.1–10.8) | 53.2 (39.2–66.7) | 13.1 | 0.708 (0.677–0.738) |
| XGBoost (t=training event rate) | 213/560/1106/121 | 66.0 (83.3) | 1.000 | 63.8 (58.5–68.7) | 27.6 (24.5–30.8) | 38.5 | 0.708 (0.677–0.738) |
| Random forest (t=0.5) | 27/18/1648/307 | 83.8 (83.3) | 0.307 | 8.1 (5.6–11.5) | 60.0 (45.5–73.0) | 14.2 | 0.693 (0.663–0.726) |
| Random forest (t=training event rate) | 210/580/1086/124 | 64.8 (83.3) | 1.000 | 62.9 (57.6–67.9) | 26.6 (23.6–29.8) | 37.4 | 0.693 (0.663–0.726) |
| **Cohort B — full cohort (evaluation n=28 152; AKI=4 706; training events=18 823)** |  |  |  |  |  |  |  |
| TinyLlama-1.1B | 545/371/23075/4161 | 83.9 (83.3) | 0.003 | 11.6 (10.7–12.5) | 59.5 (56.3–62.6) | 19.4 | 0.722 (0.714–0.729) |
| Qwen2.5-1.5B | 536/378/23068/4170 | 83.8 (83.3) | 0.006 | 11.4 (10.5–12.3) | 58.6 (55.4–61.8) | 19.1 | 0.721 (0.713–0.729) |
| SmolLM2-1.7B | 587/391/23055/4119 | 84.0 (83.3) | <0.001 | 12.5 (11.6–13.4) | 60.0 (56.9–63.0) | 20.7 | 0.719 (0.711–0.728) |
| Logistic regression (t=0.5) | 389/266/23180/4317 | 83.7 (83.3) | 0.025 | 8.3 (7.5–9.1) | 59.4 (55.6–63.1) | 14.5 | 0.701 (0.693–0.710) |
| Logistic regression (t=training event rate) | 2903/7059/16387/1803 | 68.5 (83.3) | 1.000 | 61.7 (60.3–63.1) | 29.1 (28.3–30.0) | 39.6 | 0.701 (0.693–0.710) |
| XGBoost (t=0.5) | 381/244/23202/4325 | 83.8 (83.3) | 0.014 | 8.1 (7.4–8.9) | 61.0 (57.1–64.7) | 14.3 | 0.720 (0.711–0.727) |
| XGBoost (t=training event rate) | 2996/7311/16135/1710 | 68.0 (83.3) | 1.000 | 63.7 (62.3–65.0) | 29.1 (28.2–30.0) | 39.9 | 0.720 (0.711–0.727) |
| Random forest (t=0.5) | 318/192/23254/4388 | 83.7 (83.3) | 0.022 | 6.8 (6.1–7.5) | 62.4 (58.1–66.5) | 12.2 | 0.707 (0.698–0.715) |
| Random forest (t=training event rate) | 3002/7738/15708/1704 | 66.5 (83.3) | 1.000 | 63.8 (62.4–65.2) | 28.0 (27.1–28.8) | 38.9 | 0.707 (0.698–0.715) |

Language models were fine-tuned with LoRA (final adapter after three epochs); counts refer to the generated “yes”/“no” answer (greedy decoding) and the AUC to the probability of “yes” at the first answer token. Five-fold oversampling of AKI cases was used in Cohort A except where stated. Classical models (Cohort B: spline logistic regression and tuned XGBoost and random forest; Cohort A: fixed settings) are shown at thresholds of 0.5 and of the training-set event rate. P vs NIR: one-sided exact binomial test of accuracy > no-information rate. 95% CIs for proportions by the Wilson method; AUC CIs by bootstrap (2 000 resamples). AUC, area under the receiver operating characteristic curve (PR-AUC values for Cohort B in Supplementary Table S3); FN, false negative; FP, false positive; NIR, no-information rate; PPV, positive predictive value; t, decision threshold; TN, true negative; TP, true positive.

**Figure 2:**
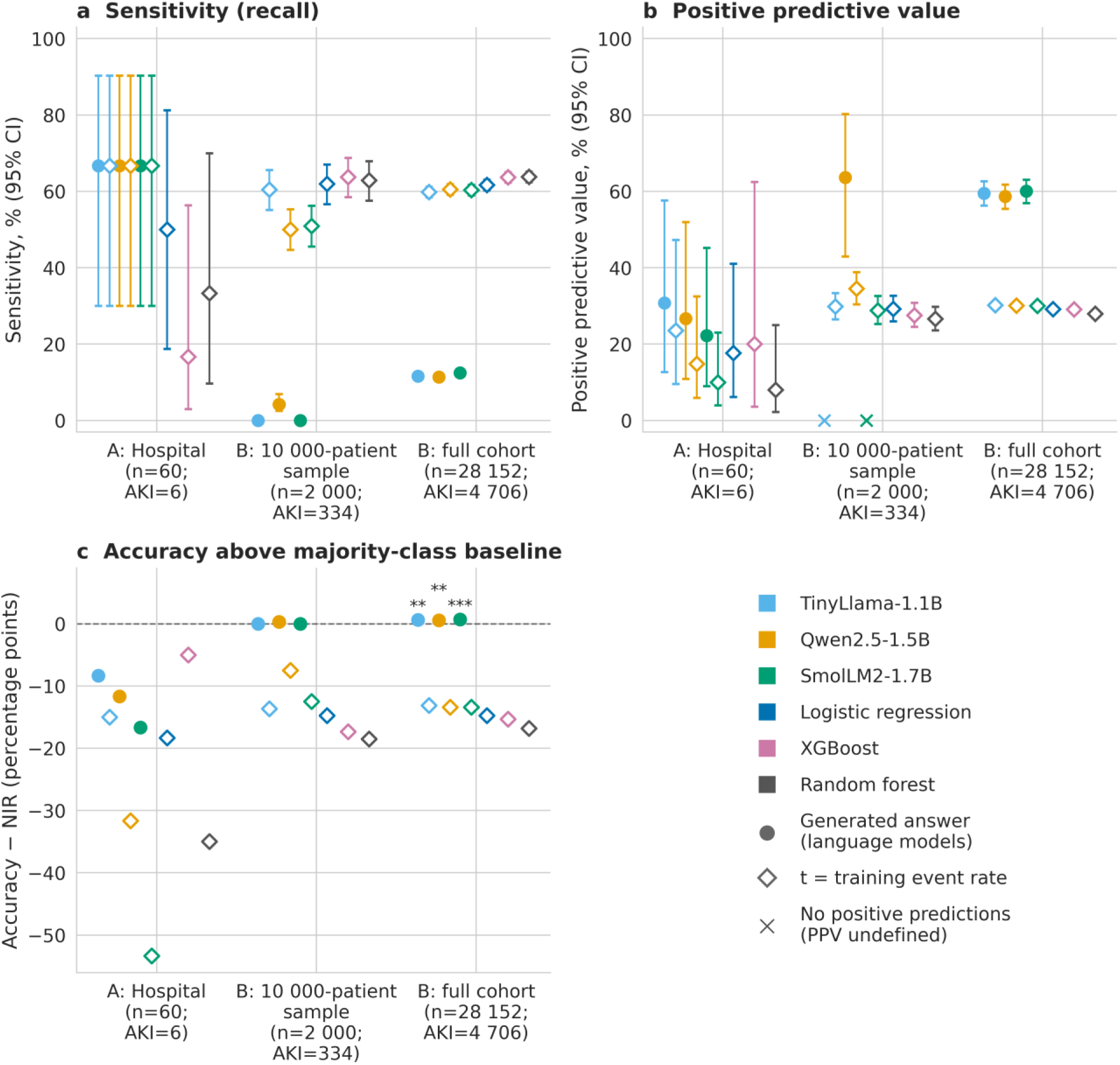
Sensitivity, positive predictive value and accuracy gain of fine-tuned language models and classical models across cohorts. (a) Sensitivity and (b) positive predictive value (PPV) with Wilson 95% confidence intervals. Filled circles show the generated answers of the language models; open diamonds show the language models [probability of “yes”] and the classical models at a cut-off equal to the training-set event rate (classical models at 0.5 are given in Table 2). Crosses mark models without any positive prediction, for which PPV is undefined. (c) Accuracy minus the no-information rate (NIR; majority-class proportion); stars indicate a one-sided exact binomial test of accuracy above the NIR: *P < 0.05, **P < 0.01, ***P < 0.001; points without stars are not significant. Evaluation-set sample sizes and AKI events are shown on the x-axis. TinyLlama trained without oversampling in Cohort A (no positive predictions) is shown in Table 2 only. The legend at lower right applies to all panels.

**Table 3:** AKI prediction at two cut-offs on the continuous score of each model.

| **Model** | **Cut-off** | **TP/FP/TN/FN** | **Sensitivity % (95% CI)** | **Specificity %** | **PPV % (95% CI)** |
|---|---|---|---|---|---|
| **Cohort A — hospital (evaluation n=60; AKI=6)** |  |  |  |  |  |
| TinyLlama-1.1B (no oversampling) | Training event rate: 0.108 | 4/12/42/2 | 66.7 (30.0–90.3) | 77.8 | 25.0 (10.2–49.5) |
| TinyLlama-1.1B (no oversampling) | Youden (training data): 0.076 | 4/17/37/2 | 66.7 (30.0–90.3) | 68.5 | 19.0 (7.7–40.0) |
| TinyLlama-1.1B | Training event rate: 0.378 | 4/13/41/2 | 66.7 (30.0–90.3) | 75.9 | 23.5 (9.6–47.3) |
| TinyLlama-1.1B | Youden (training data): 0.234 | 4/21/33/2 | 66.7 (30.0–90.3) | 61.1 | 16.0 (6.4–34.7) |
| Qwen2.5-1.5B | Training event rate: 0.378 | 4/23/31/2 | 66.7 (30.0–90.3) | 57.4 | 14.8 (5.9–32.5) |
| Qwen2.5-1.5B | Youden (training data): 0.469 | 4/15/39/2 | 66.7 (30.0–90.3) | 72.2 | 21.1 (8.5–43.3) |
| SmolLM2-1.7B | Training event rate: 0.378 | 4/36/18/2 | 66.7 (30.0–90.3) | 33.3 | 10.0 (4.0–23.1) |
| SmolLM2-1.7B | Youden (training data): 0.484 | 4/15/39/2 | 66.7 (30.0–90.3) | 72.2 | 21.1 (8.5–43.3) |
| Logistic regression | Training event rate: 0.108 | 3/14/40/3 | 50.0 (18.8–81.2) | 74.1 | 17.6 (6.2–41.0) |
| Logistic regression | Youden (training data): 0.018 | 4/36/18/2 | 66.7 (30.0–90.3) | 33.3 | 10.0 (4.0–23.1) |
| XGBoost | Training event rate: 0.108 | 1/4/50/5 | 16.7 (3.0–56.4) | 92.6 | 20.0 (3.6–62.4) |
| XGBoost | Youden (training data): 0.003 | 4/30/24/2 | 66.7 (30.0–90.3) | 44.4 | 11.8 (4.7–26.6) |
| Random forest | Training event rate: 0.108 | 2/23/31/4 | 33.3 (9.7–70.0) | 57.4 | 8.0 (2.2–25.0) |
| Random forest | Youden (training data): 0.114 | 2/20/34/4 | 33.3 (9.7–70.0) | 63.0 | 9.1 (2.5–27.8) |
| **Cohort B — 10 000-patient sample (evaluation n=2 000; AKI=334)** |  |  |  |  |  |
| TinyLlama-1.1B | Training event rate: 0.167 | 202/475/1191/132 | 60.5 (55.1–65.6) | 71.5 | 29.8 (26.5–33.4) |
| TinyLlama-1.1B | Youden (training data): 0.158 | 224/546/1120/110 | 67.1 (61.9–71.9) | 67.2 | 29.1 (26.0–32.4) |
| Qwen2.5-1.5B | Training event rate: 0.167 | 167/317/1349/167 | 50.0 (44.7–55.3) | 81.0 | 34.5 (30.4–38.8) |
| Qwen2.5-1.5B | Youden (training data): 0.150 | 190/410/1256/144 | 56.9 (51.5–62.1) | 75.4 | 31.7 (28.1–35.5) |
| SmolLM2-1.7B | Training event rate: 0.167 | 170/420/1246/164 | 50.9 (45.6–56.2) | 74.8 | 28.8 (25.3–32.6) |
| SmolLM2-1.7B | Youden (training data): 0.131 | 234/724/942/100 | 70.1 (64.9–74.7) | 56.5 | 24.4 (21.8–27.2) |
| Logistic regression | Training event rate: 0.167 | 207/502/1164/127 | 62.0 (56.7–67.0) | 69.9 | 29.2 (26.0–32.6) |
| Logistic regression | Youden (training data): 0.174 | 202/474/1192/132 | 60.5 (55.1–65.6) | 71.5 | 29.9 (26.6–33.4) |
| XGBoost | Training event rate: 0.167 | 213/560/1106/121 | 63.8 (58.5–68.7) | 66.4 | 27.6 (24.5–30.8) |
| XGBoost | Youden (training data): 0.169 | 212/553/1113/122 | 63.5 (58.2–68.5) | 66.8 | 27.7 (24.7–31.0) |
| Random forest | Training event rate: 0.167 | 210/580/1086/124 | 62.9 (57.6–67.9) | 65.2 | 26.6 (23.6–29.8) |
| Random forest | Youden (training data): 0.170 | 203/568/1098/131 | 60.8 (55.4–65.9) | 65.9 | 26.3 (23.3–29.6) |
| **Cohort B — full cohort (evaluation n=28 152; AKI=4 706)** |  |  |  |  |  |
| TinyLlama-1.1B | Training event rate: 0.167 | 2816/6507/16939/1890 | 59.8 (58.4–61.2) | 72.2 | 30.2 (29.3–31.1) |
| TinyLlama-1.1B | Youden (training data): 0.167 | 2863/6660/16786/1843 | 60.8 (59.4–62.2) | 71.6 | 30.1 (29.2–31.0) |
| Qwen2.5-1.5B | Training event rate: 0.167 | 2848/6622/16824/1858 | 60.5 (59.1–61.9) | 71.8 | 30.1 (29.2–31.0) |
| Qwen2.5-1.5B | Youden (training data): 0.160 | 2964/7218/16228/1742 | 63.0 (61.6–64.4) | 69.2 | 29.1 (28.2–30.0) |
| SmolLM2-1.7B | Training event rate: 0.167 | 2840/6620/16826/1866 | 60.3 (58.9–61.7) | 71.8 | 30.0 (29.1–31.0) |
| SmolLM2-1.7B | Youden (training data): 0.160 | 2965/7198/16248/1741 | 63.0 (61.6–64.4) | 69.3 | 29.2 (28.3–30.1) |
| Logistic regression | Training event rate: 0.167 | 2903/7059/16387/1803 | 61.7 (60.3–63.1) | 69.9 | 29.1 (28.3–30.0) |
| Logistic regression | Youden (training data): 0.171 | 2853/6799/16647/1853 | 60.6 (59.2–62.0) | 71.0 | 29.6 (28.7–30.5) |
| XGBoost | Training event rate: 0.167 | 2996/7311/16135/1710 | 63.7 (62.3–65.0) | 68.8 | 29.1 (28.2–30.0) |
| XGBoost | Youden (training data): 0.163 | 3062/7538/15908/1644 | 65.1 (63.7–66.4) | 67.8 | 28.9 (28.0–29.8) |
| Random forest | Training event rate: 0.167 | 3002/7738/15708/1704 | 63.8 (62.4–65.2) | 67.0 | 28.0 (27.1–28.8) |
| Random forest | Youden (training data): 0.180 | 2783/6786/16660/1923 | 59.1 (57.7–60.5) | 71.1 | 29.1 (28.2–30.0) |

Score: probability of “yes” for language models, predicted probability for classical models. Training event rate: event rate of the data on which the model was trained (after five-fold oversampling for the oversampled Cohort A language models). Youden: cut-off chosen on the training data (language models: training-set probability of “yes”; classical models: five-fold cross-validated training-set predictions) and applied unchanged to the evaluation set. Language-model scores are uncalibrated. 95% CIs by the Wilson method. Abbreviations as in Table 2.

In the 10 000-patient sample of Cohort B (1 338 training events), TinyLlama and SmolLM2 never answered “yes”, and Qwen2.5 did so for 22 of 2 000 patients (sensitivity 4.2%). Their P(yes) nevertheless ranked patients, with AUCs of 0.718 (TinyLlama), 0.711 (Qwen2.5) and 0.684 (SmolLM2), compared with 0.708 for logistic regression, 0.708 for XGBoost and 0.693 for random forest (DeLong all P ≥ 0.051). At 0.5, the classical models identified 7.5–8.1% of AKI cases; at the training event rate (0.167), they identified 62.0–63.8% and the language models 50.0–60.5% (Table 3).

### AKI prediction in the full multi-database cohort

With the full Cohort B (112 607 training patients, 18 823 AKI events), all three language models answered “yes” conservatively: sensitivity was 11.6% (TinyLlama), 11.4% (Qwen2.5) and 12.5% (SmolLM2), with PPVs of 58.6–60.0%. Accuracy exceeded the no-information rate of 83.28% by a small margin (83.84–83.98%; all P ≤ 0.006).

Discrimination by P(yes) was almost identical for the three models (AUC 0.719–0.722; PR-AUC 0.376–0.378), equal to that of tuned XGBoost (AUC 0.720; PR-AUC 0.371; DeLong all P ≥ 0.22) and higher than that of spline logistic regression (0.701) and random forest (0.707; all P < 0.001) (Figure 3). At 0.5, the classical models identified 6.8–8.3% of cases, an operating point similar to that of the generated answers.

**Figure 3:**
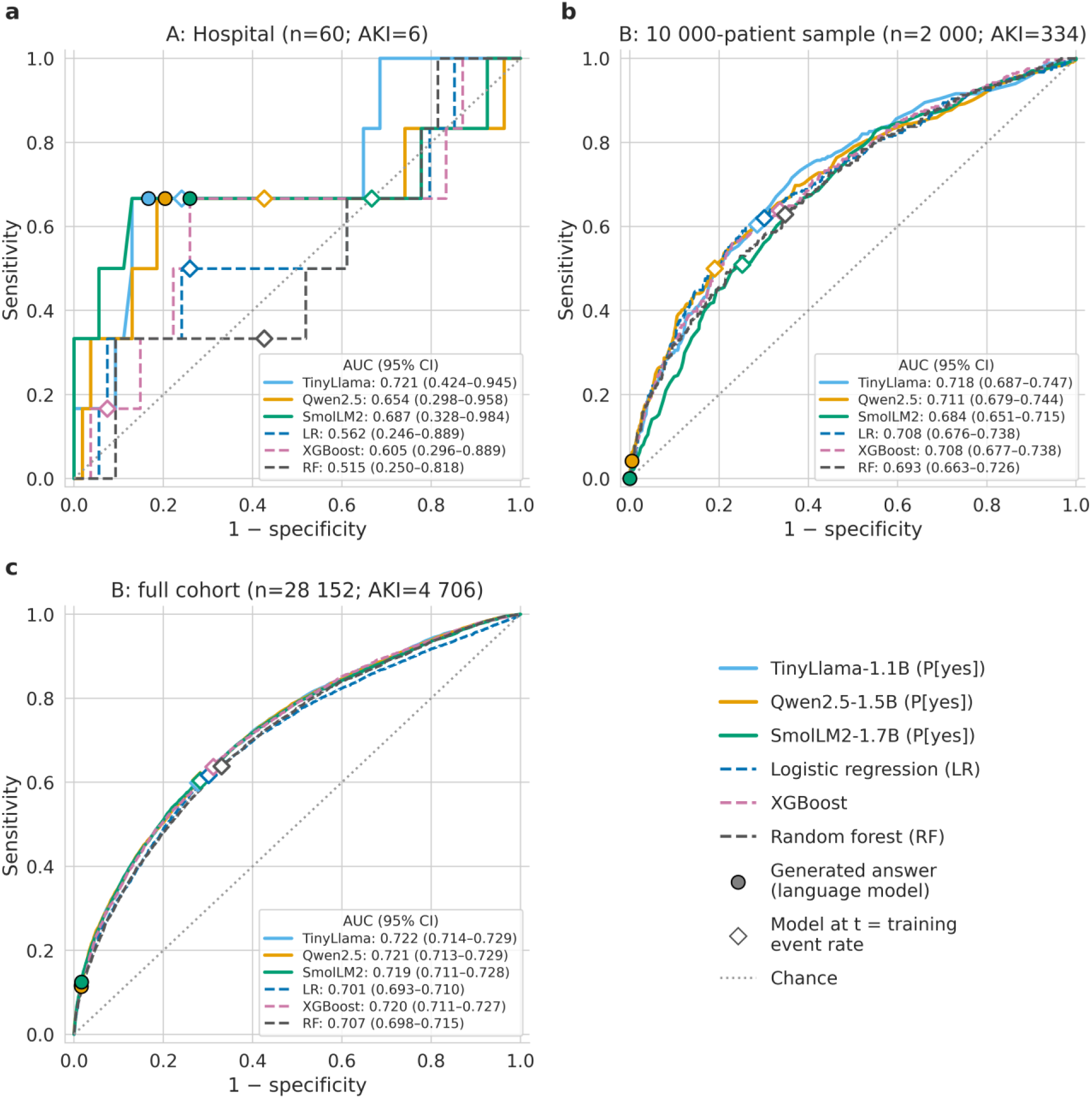
Receiver operating characteristic curves of the fine-tuned language models and the classical models. (a) Cohort A, (b) Cohort B 10 000-patient sample and (c) full Cohort B; sample size and AKI events are given in each panel title. Solid lines show the language models, based on the probability of the answer “yes” [P(yes)]; dashed lines show logistic regression (LR), XGBoost and random forest (RF). AUC and bootstrap 95% confidence interval are given in each panel legend. Filled circles mark the generated answer of each language model; open diamonds mark each model at a cut-off equal to the event rate of its training data. The dotted diagonal indicates chance performance. TinyLlama trained without oversampling in Cohort A is shown in Table 2 only. The legend at lower right applies to all panels.

Moving the cut-off raised the sensitivity of the language models (Table 3). At the training event rate (0.167), sensitivity was 59.8–60.5%, specificity 71.8–72.2% and PPV 30.0–30.2%, compared with 63.7%, 68.8% and 29.1% for XGBoost. The raw P(yes) was well calibrated (calibration intercept 0.02 to 0.05, slope 0.96; Brier score 0.124, compared with 0.125–0.126 for the classical models); Platt recalibration changed it little (Figure 4a; Supplementary Table S3). In decision curve analysis, the recalibrated language models and XGBoost had a similar net benefit, slightly above logistic regression and random forest, across threshold probabilities of 10%–30% (net benefit at 20%: language models 0.043–0.044, XGBoost 0.043, logistic regression 0.041, random forest 0.039; Figure 4b). Retraining Qwen2.5 with two further random seeds changed the AUC by at most 0.001 and the sensitivity of the generated answer by at most 0.2 percentage points (Supplementary Table S4). By sex and age group, the language models discriminated as well as XGBoost; all models discriminated less well in men and in patients aged ≥65 years (Supplementary Table S5).

**Figure 4:**
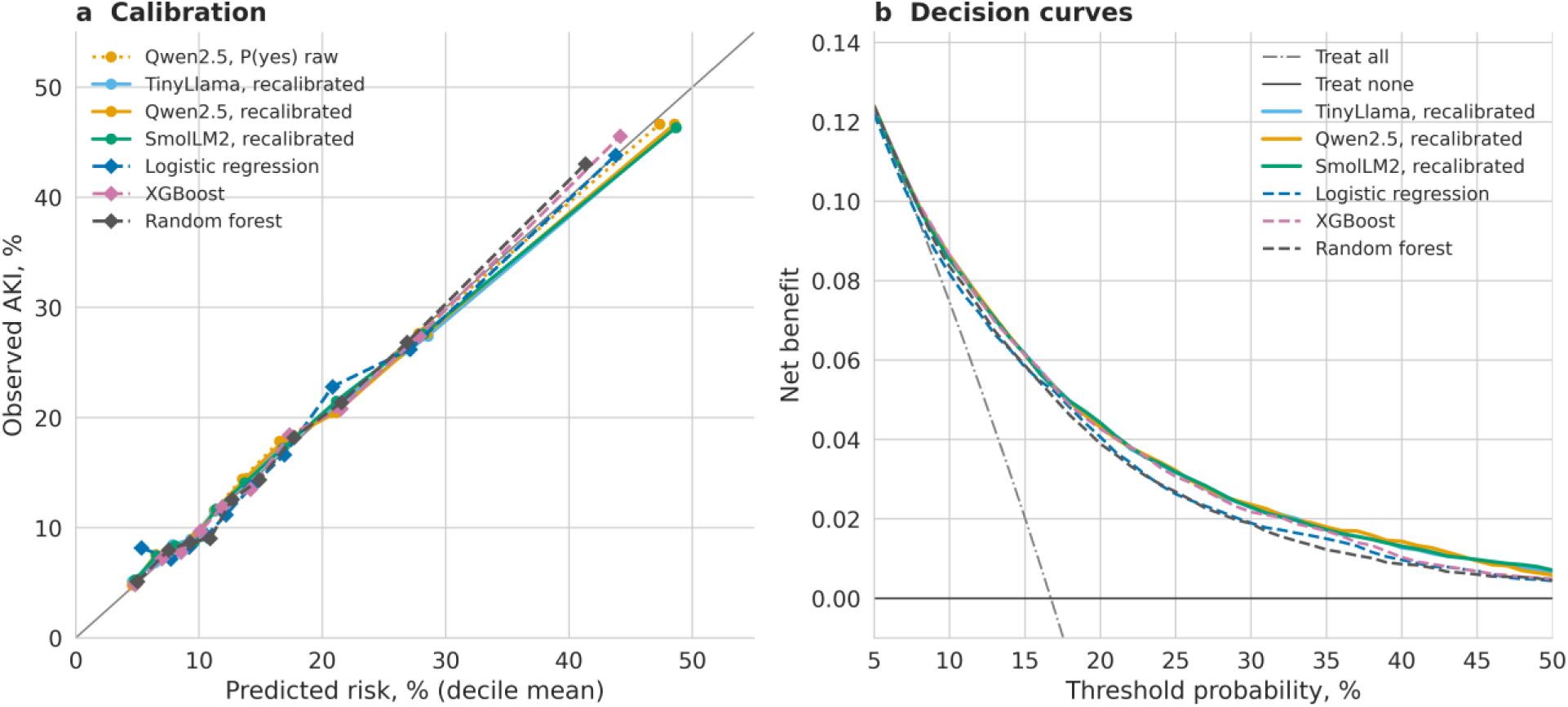
Calibration and decision curves in the full Cohort B. (a) Observed AKI proportion against mean predicted risk in deciles of predicted risk for the probability of “yes” of the three language models after Platt recalibration on the training data, for the raw probability of “yes” of Qwen2.5 and for the classical models; the diagonal indicates perfect calibration. (b) Net benefit across threshold probabilities of 5%–50% compared with treating all and treating no patients. Evaluation set n=28 152 (4 706 AKI events).

### Zero-shot probe

In the zero-shot probe, the untuned Qwen2.5 base model answered “no” for all real and all synthetic cases. Its P(yes) did not discriminate on real cases (AUC 0.53, 95% CI 0.49–0.56) and discriminated weakly on synthetic cases (0.60, 0.54–0.65).

### Controlled simulation

Mean AUCs on synthetic data were close to those on the real full Cohort B (Qwen2.5 0.688–0.716 vs 0.721, logistic regression 0.688–0.710 vs 0.701, XGBoost 0.683–0.713 vs 0.720, random forest 0.679–0.708 vs 0.707; Table 4; Figure 5a–c), and P(yes) discriminated as well as the classical models. The generated answers detected 1.9%–3.4% of cases at 5% prevalence, 4.4%–6.0% at 10% and 10.6%–13.0% at 20%, whereas at the training event rate all models detected 53%–62% (Figure 5d–f). Within each prevalence, quadrupling the sample size changed the mean AUC by ≤0.017, the mean sensitivity at the training event rate by ≤2.2 percentage points (Figure 5) and that of the generated answers by ≤1.0.

**Table 4:** Simulation: sample size × prevalence grid.

| **n** | **Prev. %** | **Qwen2.5 AUC** | **Mean AUC: LR / XGBoost / RF** | **Qwen2.5 sensitivity %, generated answer** | **Sensitivity % at t=prev.: Qwen2.5 / LR / XGBoost / RF** | **Sensitivity % at Youden: Qwen2.5 / LR / XGBoost / RF** | **Qwen2.5 specificity %: t=prev. / Youden** |
|---|---|---|---|---|---|---|---|
| 100 000 | 5 | 0.705 (0.693–0.711) | 0.705 / 0.696 / 0.697 | 2.3 (2.0–2.6) | 59.1 / 55.7 / 59.4 / 58.2 | 58.1 / 58.5 / 57.4 / 60.1 | 70.8 / 72.5 |
| 100 000 | 10 | 0.701 (0.694–0.707) | 0.703 / 0.698 / 0.694 | 4.8 (4.4–5.5) | 57.5 / 54.9 / 60.0 / 60.0 | 55.3 / 56.6 / 59.3 / 59.4 | 71.8 / 73.8 |
| 100 000 | 20 | 0.688 (0.679–0.696) | 0.688 / 0.683 / 0.679 | 11.5 (10.6–11.9) | 59.7 / 54.9 / 59.2 / 59.4 | 54.9 / 57.7 / 55.4 / 55.9 | 67.1 / 72.0 |
| 200 000 | 5 | 0.707 (0.701–0.716) | 0.706 / 0.704 / 0.699 | 2.6 (1.9–3.1) | 57.0 / 54.8 / 59.1 / 58.3 | 57.7 / 57.5 / 56.9 / 56.2 | 72.9 / 72.2 |
| 200 000 | 10 | 0.706 (0.704–0.709) | 0.704 / 0.702 / 0.698 | 5.4 (4.9–5.9) | 57.1 / 55.0 / 59.8 / 59.4 | 56.3 / 56.3 / 53.9 / 58.3 | 72.7 / 73.5 |
| 200 000 | 20 | 0.691 (0.686–0.698) | 0.689 / 0.688 / 0.681 | 11.9 (10.8–13.0) | 58.6 / 55.0 / 59.0 / 58.8 | 58.2 / 55.3 / 58.1 / 60.6 | 69.2 / 69.6 |
| 400 000 | 5 | 0.716 (0.711–0.726) | 0.710 / 0.713 / 0.708 | 3.3 (3.2–3.4) | 57.8 / 55.6 / 59.6 / 59.3 | 57.8 / 56.2 / 58.0 / 58.4 | 73.5 / 73.3 |
| 400 000 | 10 | 0.702 (0.699–0.704) | 0.698 / 0.700 / 0.692 | 5.6 (5.2–6.0) | 57.0 / 54.5 / 59.2 / 58.5 | 57.6 / 59.3 / 59.0 / 57.8 | 72.1 / 71.2 |
| 400 000 | 20 | 0.692 (0.689–0.695) | 0.688 / 0.689 / 0.682 | 11.6 (11.2–12.3) | 58.8 / 54.7 / 59.1 / 58.3 | 55.8 / 57.4 / 58.6 / 57.7 | 69.1 / 72.0 |

Parameters estimated on the training set of Cohort B (log-normal creatinine and BUN, six significant pairwise interactions); three replicates per cell, each with newly generated data and a new 80/20 split. Mean (minimum–maximum) across replicates for Qwen2.5 AUC and generated answer (greedy decoding); means across replicates otherwise. Cut-offs were applied to the probability of “yes” of Qwen2.5 and to the predicted risk of logistic regression (LR), XGBoost and random forest (RF), fitted on the same synthetic splits: the training-set event rate (t=prev.) and the cross-fitted Youden cut-off. At 0.5, the sensitivity of the classical models was ≤11.6%. Abbreviations as in Table 2.

**Figure 5:**
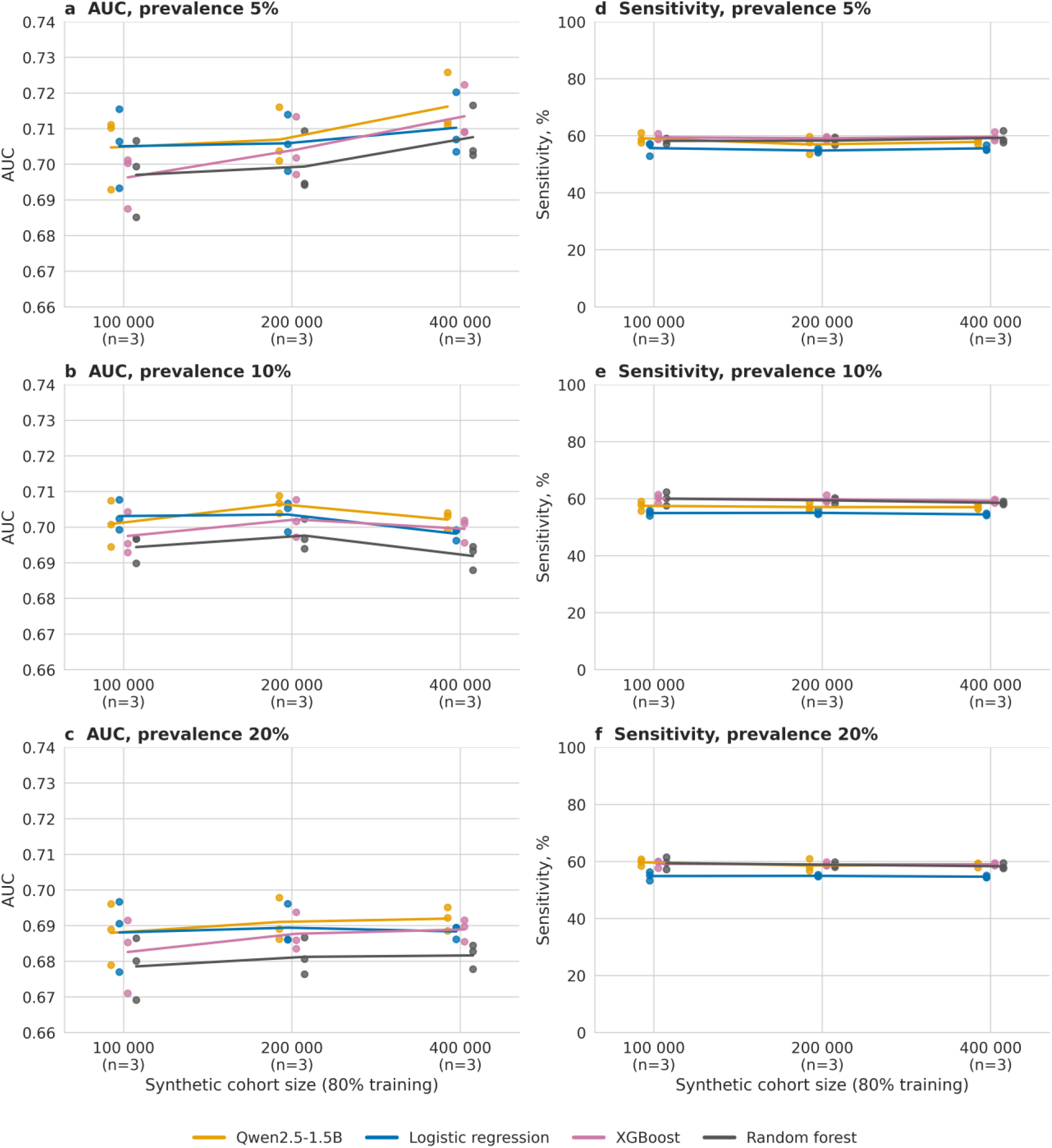
Controlled simulation (main grid): sensitivity and discrimination with increasing sample size, by simulated prevalence. (a–c) AUC and (d–f) sensitivity at a cut-off equal to the training event rate of Qwen2.5-1.5B [probability of “yes”] and of the classical models at prevalences of 5%, 10% and 20%. Individual replicates are shown, and solid lines connect the means of the three replicates per cell (n=3 per sample size, given on the x-axis). No significance tests were performed because of the small number of replicates per cell.

### Transfer from synthetic data, prevalence enrichment and leave-one-database-out validation

Trained on synthetic data, Qwen2.5 kept most of its discrimination on the real evaluation set of the full Cohort B (AUC 0.666–0.684 vs 0.721 after training on real data), as did the classical models (AUC 0.660–0.675; Table 5; Figure 6). The generated answers detected 2 to 464 of 4 706 AKI cases (0.0%–9.9%); with the synthetic training prevalence as cut-off, P(yes) detected 41%–61%.

**Table 5:** Transfer from synthetic data, prevalence enrichment and leave-one-database-out validation.

| **Training → test data** | **Test n / AKI** | **Qwen2.5 TP/FP** | **Qwen2.5 sensitivity / PPV, %** | **Qwen2.5 AUC (95% CI)** | **XGBoost AUC (95% CI)** | **RF / LR AUC** |
|---|---|---|---|---|---|---|
| **Real training data** |  |  |  |  |  |  |
| All sites → all sites | 28 152 / 4 706 | 536/378 | 11.4 / 58.6 | 0.721 (0.713–0.729) | 0.720 (0.711–0.727) | 0.707 / 0.701 |
| All sites, enriched to 20% → all sites | 28 152 / 4 706 | 898/779 | 19.1 / 53.5 | 0.720 (0.712–0.728) | 0.719 (0.711–0.727) | 0.706 / 0.701 |
| MIMIC → MIMIC | 10 110 / 1 912 | 290/284 | 15.2 / 50.5 | 0.713 (0.700–0.726) | 0.719 (0.706–0.732) | 0.703 / 0.700 |
| MIMIC → eICU-CRD | 18 042 / 2 794 | 504/529 | 18.0 / 48.8 | 0.700 (0.689–0.711) | 0.694 (0.682–0.705) | 0.694 / 0.697 |
| eICU-CRD → eICU-CRD | 18 042 / 2 794 | 336/214 | 12.0 / 61.1 | 0.721 (0.711–0.732) | 0.716 (0.705–0.727) | 0.707 / 0.711 |
| eICU-CRD → MIMIC | 10 110 / 1 912 | 118/97 | 6.2 / 54.9 | 0.710 (0.697–0.723) | 0.699 (0.686–0.711) | 0.674 / 0.672 |
| **Synthetic training data (replicate 1) → real evaluation set of the full Cohort B** |  |  |  |  |  |  |
| n=100 000, 5% | 28 152 / 4 706 | 2/0 | 0.0 / 100.0 | 0.666 (0.658–0.675) | 0.660 | 0.668 / 0.665 |
| n=200 000, 5% | 28 152 / 4 706 | 33/17 | 0.7 / 66.0 | 0.678 (0.669–0.687) | 0.667 | 0.670 / 0.668 |
| n=400 000, 5% | 28 152 / 4 706 | 9/10 | 0.2 / 47.4 | 0.683 (0.674–0.692) | 0.674 | 0.671 / 0.667 |
| n=100 000, 10% | 28 152 / 4 706 | 153/67 | 3.3 / 69.5 | 0.667 (0.657–0.676) | 0.666 | 0.669 / 0.672 |
| n=200 000, 10% | 28 152 / 4 706 | 120/53 | 2.5 / 69.4 | 0.684 (0.675–0.693) | 0.674 | 0.672 / 0.668 |
| n=400 000, 10% | 28 152 / 4 706 | 129/64 | 2.7 / 66.8 | 0.679 (0.670–0.687) | 0.674 | 0.670 / 0.669 |
| n=100 000, 20% | 28 152 / 4 706 | 370/250 | 7.9 / 59.7 | 0.679 (0.670–0.688) | 0.673 | 0.673 / 0.671 |
| n=200 000, 20% | 28 152 / 4 706 | 404/272 | 8.6 / 59.8 | 0.683 (0.674–0.692) | 0.668 | 0.671 / 0.670 |
| n=400 000, 20% | 28 152 / 4 706 | 464/344 | 9.9 / 57.4 | 0.679 (0.670–0.688) | 0.675 | 0.671 / 0.671 |

Qwen2.5-1.5B fine-tuned with LoRA (Cohort B hyperparameters, final adapter after three epochs); TP/FP, sensitivity and PPV refer to the generated answer, and the AUC to the probability of “yes”. Classical models were trained on the identical training data and evaluated on the identical patients (enrichment and leave-one-database-out: spline logistic regression and XGBoost and random forest with the settings tuned on the full Cohort B; synthetic-to-real: the fixed settings of the simulation). MIMIC comprises MIMIC-III and MIMIC-IV (one hospital); test sets are the evaluation-split patients of each database. In the synthetic-to-real analysis, classical AUCs were computed without bootstrap. FP, false positives; LR, logistic regression; RF, random forest; TP, true positives; other abbreviations as in Table 2.

**Figure 6:**
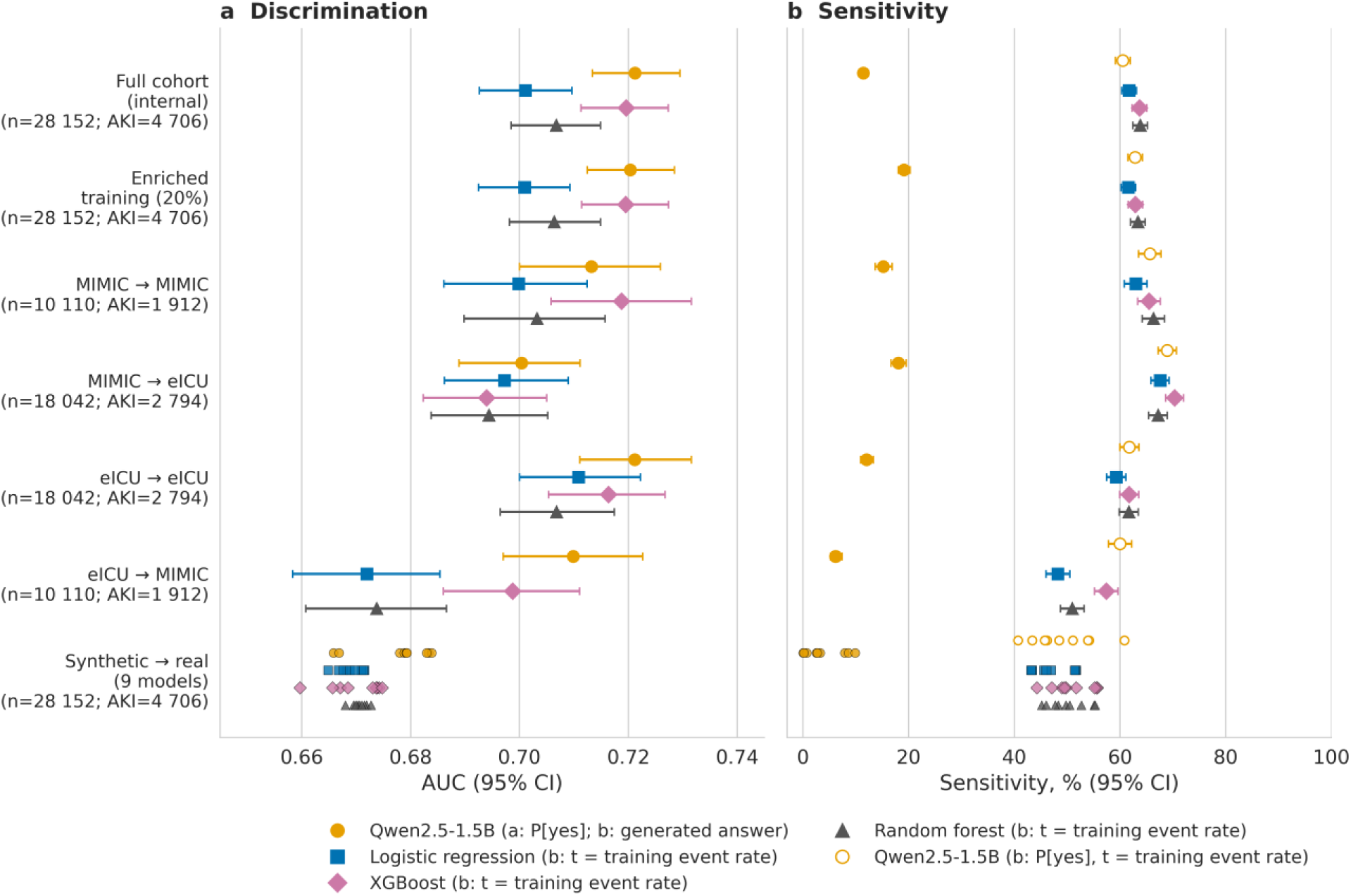
Validation of discrimination and sensitivity: prevalence enrichment, leave-one-database-out validation and transfer from synthetic to real data. (a) AUC with bootstrap 95% confidence interval of Qwen2.5-1.5B [probability of “yes”] and of the classical models; (b) sensitivity with Wilson 95% confidence interval of the generated answer of Qwen2.5 (filled circles), of the probability of “yes” of Qwen2.5 (open circles) and of the classical models (filled squares, diamonds and triangles) at a cut-off equal to the training event rate. Rows show the training and test data; test-set size and AKI events are given on the y-axis. The synthetic-to-real row shows the nine models trained on the main simulation grid as individual points. MIMIC, MIMIC-III and MIMIC-IV.

Enriching the real training data from 16.7% to 20% prevalence shifted the operating point of Qwen2.5 without changing its discrimination: sensitivity rose from 11.4% to 19.1% and PPV fell from 58.6% to 53.5% (AUC 0.720 vs 0.721). XGBoost trained on the enriched data behaved similarly at 0.5 (sensitivity 11.8%; PPV 55.4%; AUC 0.719).

Trained on MIMIC, Qwen2.5 reached an AUC of 0.713 in MIMIC and 0.700 in eICU-CRD; trained on eICU-CRD, it reached 0.721 in eICU-CRD and 0.710 in MIMIC. The corresponding AUCs of XGBoost were 0.719, 0.694, 0.716 and 0.699, and those of logistic regression 0.672–0.711. The generated answers had a sensitivity of 6.2–18.0% and a PPV of 49–61%; a cut-off at the training event rate of the training database gave a sensitivity of 60–69% (Supplementary Table S6).

## Discussion

In this study, three language models fine-tuned on local hardware behaved very similarly to established machine-learning models in predicting AKI. Their probability of answering “yes” discriminated AKI as well as tuned gradient boosting and slightly better than spline logistic regression, was equally well calibrated and gave a similar net benefit; for TinyLlama and Qwen2.5, this already held with 1 338 positive training examples. Even their apparent weakness was shared: the generated answers rarely said “yes” and, even with 18 823 positive examples, identified only about one in eight cases, comparable to the 7%–8% of the classical models at a threshold of 0.5. In the simulations, Qwen2.5 and the classical models again matched in discrimination and, at the same cut-off, in sensitivity, which depended on prevalence and cut-off rather than on sample size.

Our findings contrast with reports of high performance of LLM-based AKI and outcome prediction.^13,14^ Those systems used much larger models, far more admissions and rich longitudinal data. Our setting was deliberately closer to what a single centre could deploy locally: small models and a limited set of routinely measured variables. The modest discrimination of all models (AUC ≤0.72) shows that these predictors carry limited information, consistent with prior AKI models based on similar variables.^9^

The gap between discrimination and generated answer has a simple explanation. Generating the more probable word is equivalent to a threshold of 0.5 on the model’s probability of “yes”. At an incidence of 17%, few patients reach this threshold even when the ranking is good, just as the classical models at 0.5 identified fewer than 9% of cases. The enrichment experiment supports this interpretation: training at 20% prevalence raised sensitivity without changing the AUC, and XGBoost trained on the same data behaved similarly at 0.5. Enrichment and oversampling therefore move the threshold rather than improve the model, and they distort predicted risks.^41^ Reading out the answer probability and choosing the threshold for the clinical purpose^40^ is simpler and needs no retraining: a cut-off at the training event rate raised sensitivity from about 11% to about 61%, at a PPV of about 30%. In summary, the language models behaved like the classical models in both respects: their answer probability performed like the best classical model, and their generated answers like any model at a threshold of 0.5.

Language and classical models also behaved alike in the other analyses: trained on synthetic data, both transferred to real patients with only a moderate loss of discrimination (AUC 0.66–0.68, compared with 0.70–0.72 after training on real data), so the simulation captured most, but not all, of the real-data structure. Across databases and in subgroups of sex and age, the language models discriminated as well as XGBoost. Their limitation therefore lies in how their output is used rather than in what they learn.

All models were compared on identical patient-level splits and predictors, against a prespecified spline logistic regression and tuned tree-based models. To our knowledge, this is the first study to test small, locally fine-tuned language models for AKI prediction across a more than 450-fold range of training-set sizes and to separate the effects of sample size and prevalence in a controlled simulation. All models were evaluated deterministically, a zero-shot probe tested whether memorized knowledge explained the results, and the workflow ran on local hardware without transferring patient data.

The study also has important limitations. First, Cohort A was small relative to recommendations for prediction model development:^42^ its evaluation set contained only six AKI cases, and only Qwen2.5 in the full Cohort B was trained with more than one random seed. Second, eGFR at admission assumes a steady state and is only an approximation in patients who develop AKI, and the AKI definitions differed between cohorts: Cohort A used the first creatinine of the hospital stay as baseline, whereas Cohort B used the lowest creatinine in the first 24 hours of the ICU stay, which can miss AKI that began before ICU admission.^43^ Third, requiring a creatinine measurement after the landmark selects patients who remained in the ICU, and AKI was assessed only to day 7 and without urine output. Fourth, the simulation used a parametric data-generating model that did not capture all of the real-data structure and covered only three sample sizes and three prevalences, and because of limited computing power only Qwen2.5 was trained on synthetic data; its findings should not be extrapolated beyond this range. Finally, validation across sites was limited to databases within one harmonized US data source, and clinical free text, which LLMs are designed to read, was not studied.

For clinical practice, small local language models can be handled like any other machine-learning classifier, but their generated yes/no answer should not be used as an AKI classifier. A high accuracy can hide a model that never predicts the outcome, so sensitivity, PPV and comparison with the no-information rate should always be reported.^37^ When the answer probability is used, however, small local models trained on large datasets can match established machine-learning methods while keeping patient data on local hardware, provided that the threshold is chosen deliberately. Future work should validate the recalibrated probability in external data and test in larger cohorts, for example with the free-text notes of MIMIC-IV, whether clinical text adds information beyond structured variables.

## Disclosure

All the authors declared no competing interests.

## Data Sharing Statement

The intensive care data analysed in Cohort B were derived from MIMIC-III, MIMIC-IV and eICU-CRD, which are available to credentialed users on PhysioNet (https://physionet.org) under the PhysioNet Credentialed Health Data License.^27,29,31^ They were harmonized with the publicly available reprodICU pipeline.^26^ Patient-level data of Cohort A cannot be shared publicly because they contain clinical free text that cannot be fully deidentified; this restriction is imposed by the ethics committee of the county of Brandenburg, Germany and German data protection law. Deidentified structured data of Cohort A are available from the corresponding author on reasonable request, subject to approval by this committee and a data use agreement. The complete analysis code, including cohort construction, fine-tuning, simulation and evaluation scripts, is available at https://github.com/awbene/aki-llm-prediction (archived release v1.0.0: https://doi.org/10.5281/zenodo.24789316). The Supplementary Methods give an overview of the scripts. The semi-synthetic simulation data can be regenerated with these scripts. The fine-tuned model adapters are not shared publicly because they were trained on patient-level data, which language models can memorize. Adapters trained on PhysioNet data are currently under review to be deposited on PhysioNet under the same credentialed-access license. Cohort A adapters are available on request under the conditions above.

## Supporting information

TRIPOD-AI Checklist

TRIPOD-AI Abstract Checklist

## Data Availability

The intensive care data analysed in Cohort B were derived from MIMIC-III, MIMIC-IV and eICU-CRD, which are available to credentialed users on PhysioNet (https://physionet.org) under the PhysioNet Credentialed Health Data License.27,29,31 They were harmonized with the publicly available reprodICU pipeline.26 Patient-level data of Cohort A cannot be shared publicly because they contain clinical free text that cannot be fully deidentified; this restriction is imposed by the ethics committee of the county of Brandenburg, Germany and German data protection law. Deidentified structured data of Cohort A are available from the corresponding author on reasonable request, subject to approval by this committee and a data use agreement. The complete analysis code, including cohort construction, fine-tuning, simulation and evaluation scripts, is available at https://github.com/awbene/aki-llm-prediction (archived release v1.0.0: https://doi.org/10.5281/zenodo.24789316). The Supplementary Methods give an overview of the scripts. The semi-synthetic simulation data can be regenerated with these scripts. The fine-tuned model adapters are not shared publicly because they were trained on patient-level data, which language models can memorize. Adapters trained on PhysioNet data are currently under review to be deposited on PhysioNet under the same credentialed-access license. Cohort A adapters are available on request under the conditions above.

https://physionet.org/content/mimiciv/3.1/

## Acknowledgements

None.

## Funding

This research did not receive any specific grant from funding agencies in the public, commercial, or not-for-profit sectors.

## Author Contributions

BM helped analyze the ICU data sets, constructed the simulations and helped with preparing and proofreading the code and the manuscript. JD collected the data of Cohort A, did analyses of this dataset and helped with writing. WS did literature research and helped with writing. OR helped with writing and proof reading. DP analyzed the data of Cohort B and helped finalizing the manuscript. SE helped with manuscript drafting and analyzing the results of the simulations.

## Supplementary Material

TRIPOD+AI checklist.

Supplementary Methods. Code availability and overview of the scripts; methods details (prompt, inference, comparator models, simulation and statistical tests); decoding, checkpoints and tokenization.

Supplementary Figure S1. Participant flow in Cohort A (a) and Cohort B (b).

Supplementary Figure S2. Histograms of the continuous predictors in Cohort A (single-centre hospital cohort, n=300).

Supplementary Figure S3. Histograms of the continuous predictors in Cohort B (reprodICU full cohort, n=140 759).

Supplementary Table S1. Tuned and untuned comparator models in Cohort B.

Supplementary Table S2. Characteristics of the training and evaluation sets in Cohorts A and B.

Supplementary Table S3. Calibration, Brier score and PR-AUC in Cohort B, before and after recalibration.

Supplementary Table S4. Run-to-run variation of Qwen2.5-1.5B in the full Cohort B (random seeds 42, 43 and 44).

Supplementary Table S5. Discrimination, sensitivity and positive predictive value by sex and age group in the full Cohort B.

Supplementary Table S6. Qwen2.5-1.5B and the classical models at the training event rate in the validation analyses.

## Declaration of Generative AI and AI-Assisted Technologies in the Manuscript Preparation Process

During the preparation of this work the authors used Claude (Anthropic, San Francisco, CA, USA) to assist with writing the analysis code and with drafting and editing the manuscript. After using this tool, the authors reviewed and edited the content as needed and take full responsibility for the content of the published article.

## Notes

### Competing Interest Statement

The authors have declared no competing interest.

### Author Declarations

The study was appoved by the ethics committee of the county of Brandenburg, Germany (approval number 2026-16-BO-ff, 15 May 2026).

