## Supplemental Material for "Fine-Tuned Language Models Predicting Acute Kidney Injury from Structured Data"


**Content**



- Supplementary Methods. Code availability and reproduction (Section S1); methods details: prompt, inference, comparator models, simulation and statistical tests (Section S2); decoding, checkpoints and tokenization (Section S4)
- Supplementary Figure S1. Participant flow in Cohorts A and B (Section S3)
- Supplementary Figure S2. Histograms of the continuous predictors in Cohort A (Section S3)
- Supplementary Figure S3. Histograms of the continuous predictors in Cohort B (Section S3)
- Supplementary Table S1. Tuned and untuned comparator models in Cohort B (Section S5)
- Supplementary Table S2. Characteristics of the training and evaluation sets (Section S6)
- Supplementary Table S3. Calibration, Brier score and PR-AUC in Cohort B (Section S7)
- Supplementary Table S4. Run-to-run variation of Qwen2.5-1.5B (Section S8)
- Supplementary Table S5. Performance by sex and age group in the full Cohort B (Section S9)
- Supplementary Table S6. Cut-offs in the validation analyses (Section S10)
- TRIPOD+AI checklist and TRIPOD+AI for Abstracts checklist (appended at the end of the PDF version of this file)



#### Supplementary Methods

##### S1. Code availability and reproduction

The complete, commented analysis code is publicly available at https://github.com/awbene/aki-llm-prediction (MIT licence) (archived release v1.0.0: https://doi.org/10.5281/zenodo.24789316) and is not reproduced here. Patient-level data and the fine-tuned adapters are not part of the repository (see Data Sharing Statement). The analysis has two layers:

- Upstream pipeline (folder pipeline/): cohort construction, text serialization, LoRA fine-tuning of the three language models, the semi-synthetic simulation and the deterministic inference with the generated answer and the probability of “yes” [P(yes)] per patient. These scripts ran on one 8-GB consumer GPU.
- Main analysis script (analysis/analysis.py): reads those outputs, fits the comparator models on the identical splits, performs all statistical tests and writes every table and figure of the manuscript. Run time is about 25 minutes on a multi-core workstation CPU.

GPU time (training, from the training logs; inference added about 6 hours in total): Cohort B, three models on the full cohort 15.4 hours, two additional Qwen2.5 seeds 10.5 hours, prevalence enrichment 4.4 hours, leave-one-database-out 5.2 hours, 10 000-patient sample 1.1 hours; Cohort A, eight configurations 0.2 hours; simulation, about 78.5 hours per replicate (236 hours for three replicates).

Environment: Python 3.10; pandas 2.3, NumPy, SciPy, statsmodels, scikit-learn, XGBoost, matplotlib 3.10, seaborn 0.13; for fine-tuning PyTorch 2.10 (CUDA 12.8), Hugging Face Transformers, PEFT and datasets (versions in requirements.txt). After the upstream outputs are in place, all tables and figures are reproduced with:

```
python analysis/analysis.py        # results/*.csv|json and figures/*.png
python analysis/figure_s3_flow.py  # Supplementary Figure S1
```

**Overview of the scripts**

- **pipeline/build_cohortA_text_en.py**: Cohort A: English TabLLM-style text of the 20 admission variables
- **pipeline/train_aki_cohortA_en.py, run_cohortA_en.sh**: Cohort A: LoRA fine-tuning (four configurations) and inference with P(yes)
- **pipeline/build_reprodicu_landmark_cohort.py**: Cohort B: cohort with the 24-hour landmark, exclusions and participant flow (Supplementary Figure S1)
- **pipeline/prepare_reprodicu_lm_data.py**: Cohort B: text serialization; 80/20 splits of the full cohort and the 10 000-patient sample; enriched and leave-one-database-out training sets
- **pipeline/aki_validation_extra.py**: LoRA fine-tuning (Cohort B hyperparameters) and batched greedy inference with P(yes), also for the untuned base model (zero-shot probe)
- **pipeline/run_lm.sh, run_lm2.sh, run_lm3.sh**: GPU queues: Cohort B models, seeds, enrichment, leave-one-database-out, training-set P(yes), zero-shot probe on real cases, tokenization check (Section S4)
- **pipeline/estimate_sim_params_v6.py**: Simulation: parameters estimated on the training set of Cohort B (Section S2.4)
- **pipeline/simulate_scaling_data_v6.py**: Simulation: synthetic cohorts of the 3 × 3 grid, three replicates
- **pipeline/run_sim_v6.sh, run_zeroshot_v6.sh, make_zeroshot_synthetic.py**: Simulation: Qwen2.5 training and inference, synthetic-to-real transfer, zero-shot probe on synthetic cases
- **analysis/analysis.py**: Comparator models, all statistics, Tables 1–5, Supplementary Tables S1–S6, Figures 1–6 and Supplementary Figures S2–S3
- **analysis/figure_s3_flow.py, figure_s1a_flow_cohortA.py**: Supplementary Figure S1 (participant flow in Cohorts B and A)

### S2. Methods details

#### S2.1 Text serialization and prompt

Both cohorts used the same prompt. The example below is a synthetic patient from the simulation (not a real patient); Cohort B and the simulation used the same ten predictors and text template, Cohort A its 20 admission variables in the same style, with missing values written as “not available”. During training, the answer “yes” or “no” followed by the end-of-sequence token was appended, and the loss was computed on these tokens only.

```
The age is 80 years. The sex is male. The median serum creatinine in the
first 24 hours of the ICU stay is 0.81 mg/dL. The first serum creatinine of
the ICU stay is 0.80 mg/dL. The blood urea nitrogen (BUN) is 35.0 mg/dL. The
BUN-to-creatinine ratio is 43.1. The serum sodium is 137 mmol/L. The serum
potassium is 4.2 mmol/L. The serum chloride is 102 mmol/L. The serum
bicarbonate is 24 mmol/L.

Does this patient develop acute kidney injury during this hospitalization?
Yes or no?
Answer:
```

#### S2.2 Inference

Each model generated up to three new tokens with greedy decoding (do_sample=False); an answer containing “yes” was classified as AKI. P(yes) was computed from the logits of the first answer token as the softmax over the tokens “yes” and “no” only. For TinyLlama, the tokenizer added a beginning-of-sequence token at inference that was absent in training; repeating the inference without it did not change the results (Section S4).

#### S2.3 Comparator models

Cohort A, the simulation and the untuned reference in Cohort B used logistic regression (L2 penalty, C=1), XGBoost (200 trees, maximum depth 4, learning rate 0.1) and random forest (300 trees, maximum depth 8), with training-set median imputation and missing-value indicators. In Cohort B, logistic regression used log-transformed creatinine, BUN and BUN-to-creatinine ratio and cubic B-splines with four knots at quantiles for all continuous predictors (L2 penalty). XGBoost (20 settings) and random forest (10 settings) were tuned by randomized search with stratified three-fold cross-validation on the training set (AUC), from these grids: XGBoost, trees 200/400/800, maximum depth 2/3/4/6, learning rate 0.02/0.05/0.1, subsample 0.7/0.85/1.0, column subsample 0.6/0.8/1.0, minimum child weight 1/5/20; random forest, trees 300/500, maximum depth 6/8/12/16/unlimited, minimum leaf size 1/5/20/50, features per split square root or 50%.

Selected settings, 10 000-patient sample: XGBoost 400 trees, depth 4, learning rate 0.02, subsample 0.7, column subsample 1.0, minimum child weight 5 (CV AUC 0.680); random forest 300 trees, depth 8, minimum leaf size 5, features per split sqrt (CV AUC 0.681).

Selected settings, full cohort: XGBoost 800 trees, depth 2, learning rate 0.1, subsample 0.85, column subsample 1.0, minimum child weight 20 (CV AUC 0.723); random forest 300 trees, depth unlimited, minimum leaf size 50, features per split sqrt (CV AUC 0.710).

#### S2.4 Simulation

All parameters were estimated on the training set of Cohort B. Predictors were drawn from a Gaussian copula with the empirical means, standard deviations and latent correlation matrix; creatinine and BUN were log-normal, and the first creatinine was generated from the median creatinine with a multiplicative noise (SD of the log ratio 0.055). The outcome followed a logistic model with the estimated standardized main effects and the 6 of ten prespecified pairwise interactions that were significant ($P<0.05$) when added singly (bicarbonate × median creatinine; bicarbonate × BUN; age × median creatinine; chloride × bicarbonate; age × BUN; median creatinine × BUN); the logistic-regression AUC on the real evaluation set was 0.675 without and

0.681 with these interactions. Patients were assigned at random to three sites with random effects (SD 0.35 on the logit scale), and the intercept was calibrated numerically to the target prevalence. Each replicate generated new data and a new stratified 80/20 split from its own seed ($6060 \cdot 1000 + n + \mathrm{round}(1000 \cdot \mathrm{prevalence}) + \mathrm{replicate}$). For the zero-shot probe, 2 000 synthetic cases were sampled (seed 42) from the evaluation set of the cell with n=100 000, 5% prevalence, replicate 1.

#### S2.5 Statistical tests

Categorical variables were compared following Lydersen et al. (Stat Med 2009;28:1159–75): in Cohort A (2 × 2 tables, $N \le 1000$) with an exact unconditional test using Pearson’s statistic (Suissa–Shuster) and the Berger–Boos correction ($\gamma=0.001$; the P value is maximized over a 99.9% Clopper–Pearson interval of the common proportion, plus $\gamma$), in Cohort B with Pearson’s chi-square test without continuity correction. The implementation reproduces the worked example of that paper ($P=0.0281$ without and 0.0291 with the correction). Fisher’s exact test and Yates’ correction were not used. AUC confidence intervals are percentile bootstrap intervals (2 000 resamples, seed 42), proportions have Wilson intervals, AUCs on the same patients were compared with the DeLong test, and accuracy was compared with the no-information rate by a one-sided exact binomial test.

#### S2.6 Use of the models in practice

Input data. The models require all ten Cohort B predictors from the first 24 hours of the ICU stay; patients with a missing predictor were excluded from Cohort B, so the models were not evaluated with missing inputs. In Cohort A, missing values were written as “not available” for the language models and imputed for the classical models. Implausible creatinine values were excluded. A deployed model would therefore need complete, plausibility-checked laboratory values or a separately validated strategy for missing inputs. Users. Once the predictors are extracted from the health record, no user interaction is needed to obtain P(yes); local technical expertise is required to run the model on hospital hardware, to recalibrate it and to choose a cut-off for the intended clinical purpose.

Uniform processing. Data pre-processing, text serialization and outcome assessment were identical for all patients of a cohort, irrespective of sex, age or source database; in Cohort B, the outcome was derived algorithmically from the creatinine values with the same rules for every patient.

### S3. Participant flow and distributional assessment (visual)

Continuous variables were inspected with histograms; no formal normality tests were used. The upper 0.5% of each variable is clipped for display only. Decisions: all Cohort A variables median (IQR) (AKI group n=32); in Cohort B, chloride and bicarbonate approximately symmetric (mean ± SD, Welch’s t-test); age, creatinine, BUN, BUN/creatinine ratio, sodium and potassium skewed or heavy-tailed (median [IQR], Mann-Whitney U).

**a**

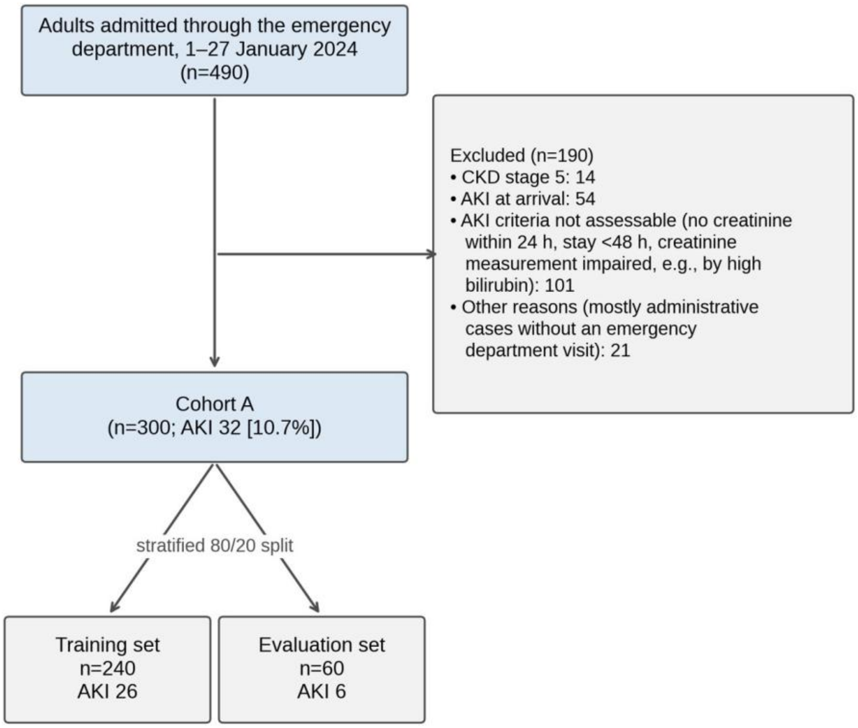

Adults admitted through the emergency department, 1–27 January 2024 (n=490)
Excluded (n=190)
• CKD stage 5: 14
• AKI at arrival: 54
• AKI criteria not assessable (no creatinine within 24 h, stay <48 h, creatinine measurement impaired, e.g., by high bilirubin): 101
• Other reasons (mostly administrative cases without an emergency department visit): 21
Cohort A (n=300; AKI 32 [10.7%])
stratified 80/20 split
Training set n=240 AKI 26
Evaluation set n=60 AKI 6

**b**

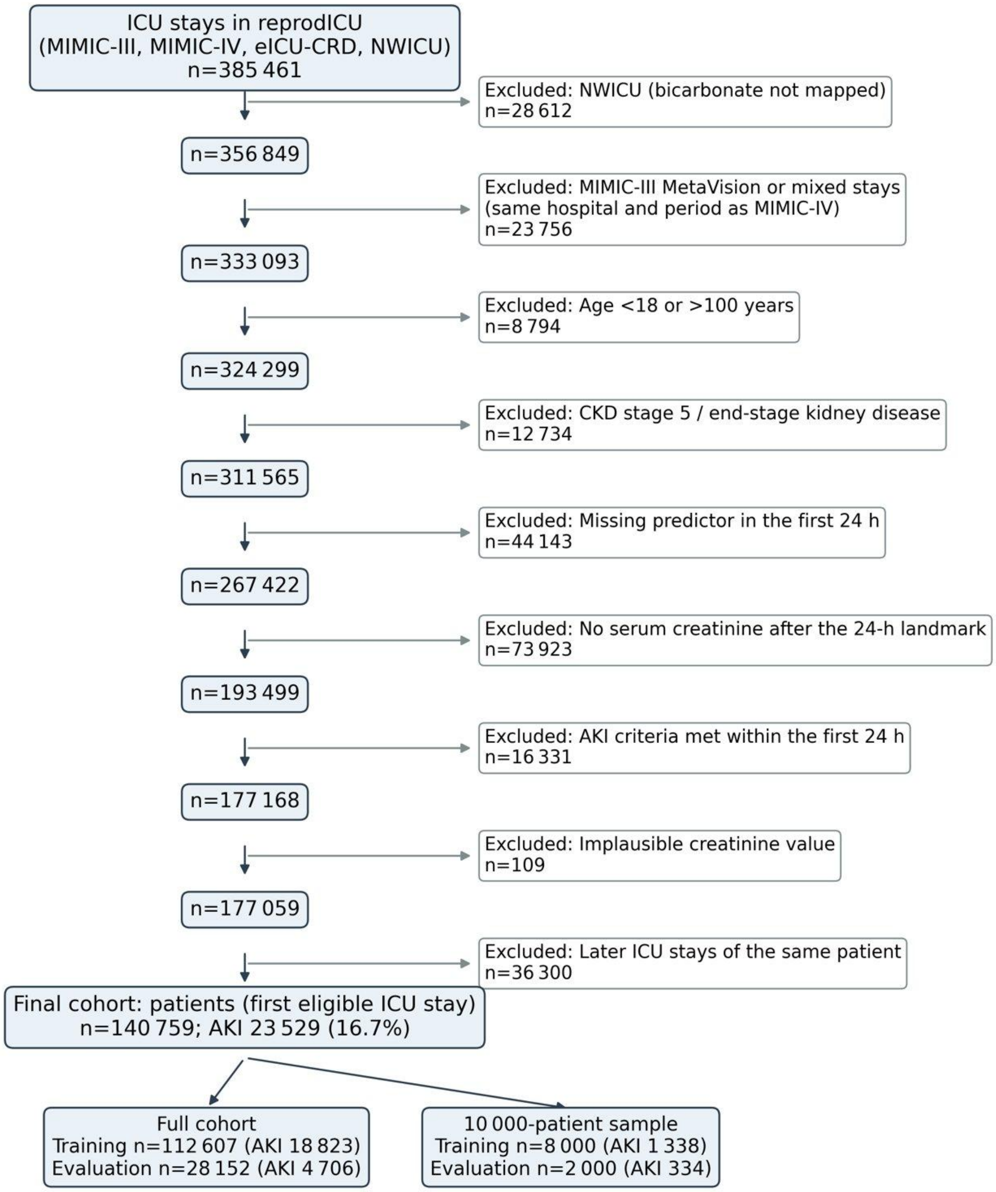


*Supplementary Figure S1. Participant flow in (a) Cohort A and (b) Cohort B. (a) Adults admitted through the emergency department of University Clinics Brandenburg in January 2024; exclusion counts from the screening of the study team. (b) Exclusions were applied in the order shown (pipeline/build_reprodicu_landmark_cohort.py); the landmark is 24 hours after ICU admission. The 10 000-patient sample is a stratified random sample of the final cohort. AKI, acute kidney injury; CKD, chronic kidney disease.*

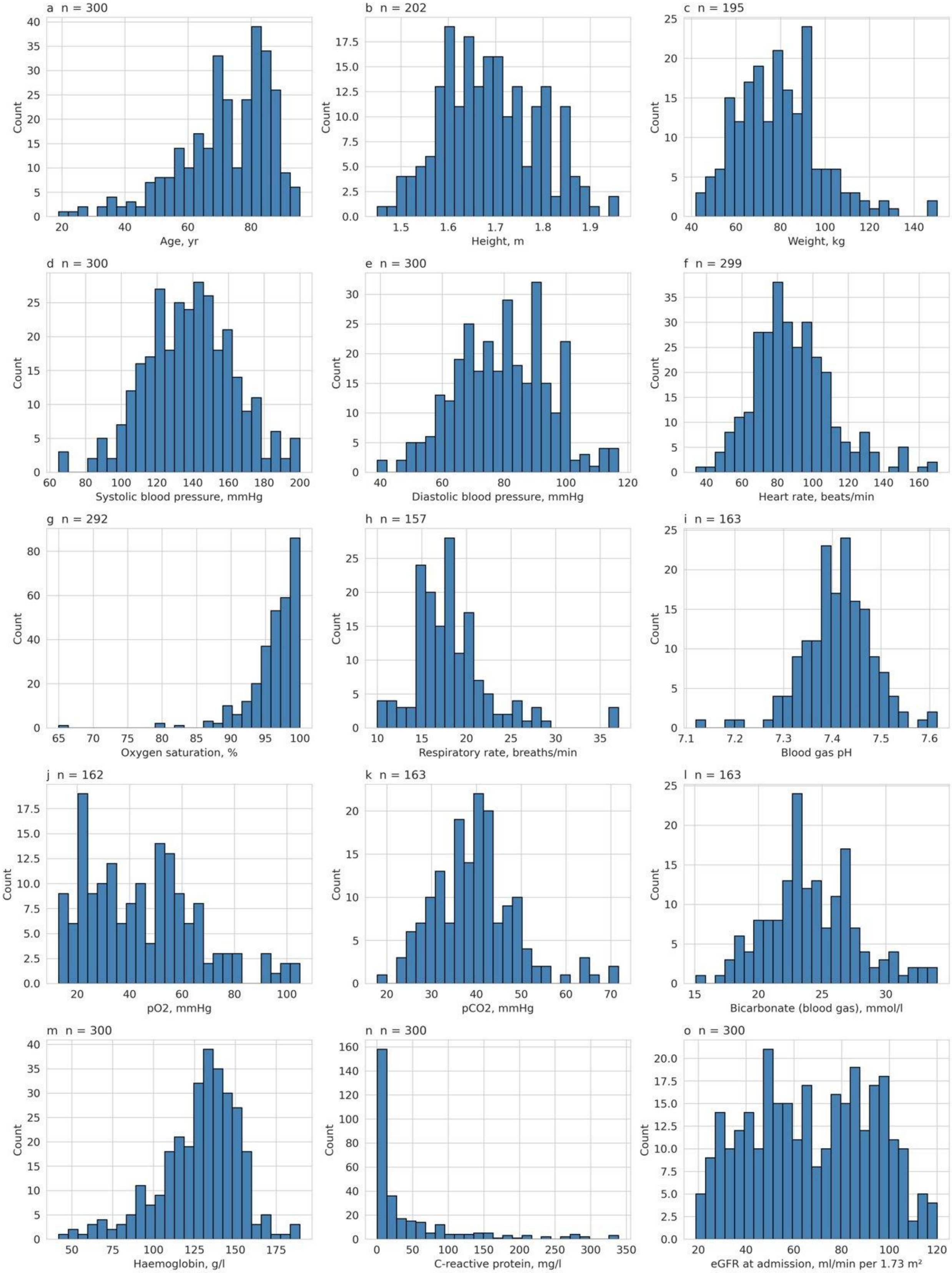

a n = 300
Count
0 5 10 15 20 25 30 35 40
20 40 60 80
Age, yr
b n = 202
Count
0.0 2.5 5.0 7.5 10.0 12.5 15.0 17.5
1.5 1.6 1.7 1.8 1.9
Height, m
c n = 195
Count
0 5 10 15 20 25
40 60 80 100 120 140
Weight, kg
d n = 300
Count
0 5 10 15 20 25
60 80 100 120 140 160 180 200
Systolic blood pressure, mmHg
e n = 300
Count
0 5 10 15 20 25 30
40 60 80 100 120
Diastolic blood pressure, mmHg
f n = 299
Count
0 5 10 15 20 25 30 35
40 60 80 100 120 140 160
Heart rate, beats/min
g n = 292
Count
0 20 40 60 80
65 70 75 80 85 90 95 100
Oxygen saturation, %
h n = 157
Count
0 5 10 15 20 25
10 15 20 25 30 35
Respiratory rate, breaths/min
i n = 163
Count
0 5 10 15 20 25
7.1 7.2 7.3 7.4 7.5 7.6
Blood gas pH
j n = 162
Count
0.0 2.5 5.0 7.5 10.0 12.5 15.0 17.5
20 40 60 80 100
pO2, mmHg
k n = 163
Count
0 5 10 15 20
20 30 40 50 60 70
pCO2, mmHg
l n = 163
Count
0 5 10 15 20 25
15 20 25 30
Bicarbonate (blood gas), mmol/l
m n = 300
Count
0 5 10 15 20 25 30 35 40
50 75 100 125 150 175
Haemoglobin, g/l
n n = 300
Count
0 20 40 60 80 100 120 140 160
0 50 100 150 200 250 300 350
C-reactive protein, mg/l
o n = 300
Count
0.0 2.5 5.0 7.5 10.0 12.5 15.0 17.5 20.0
20 40 60 80 100 120
eGFR at admission, ml/min per 1.73 $m^2$

*Supplementary Figure S2. Histograms of the 15 continuous predictors in Cohort A (single-centre hospital cohort, n=300). Each panel shows the distribution of one predictor in the patients with a recorded value (n in the panel title); the upper 0.5% of values is clipped for display. The histograms were used to choose between mean ± SD and median (interquartile range).*

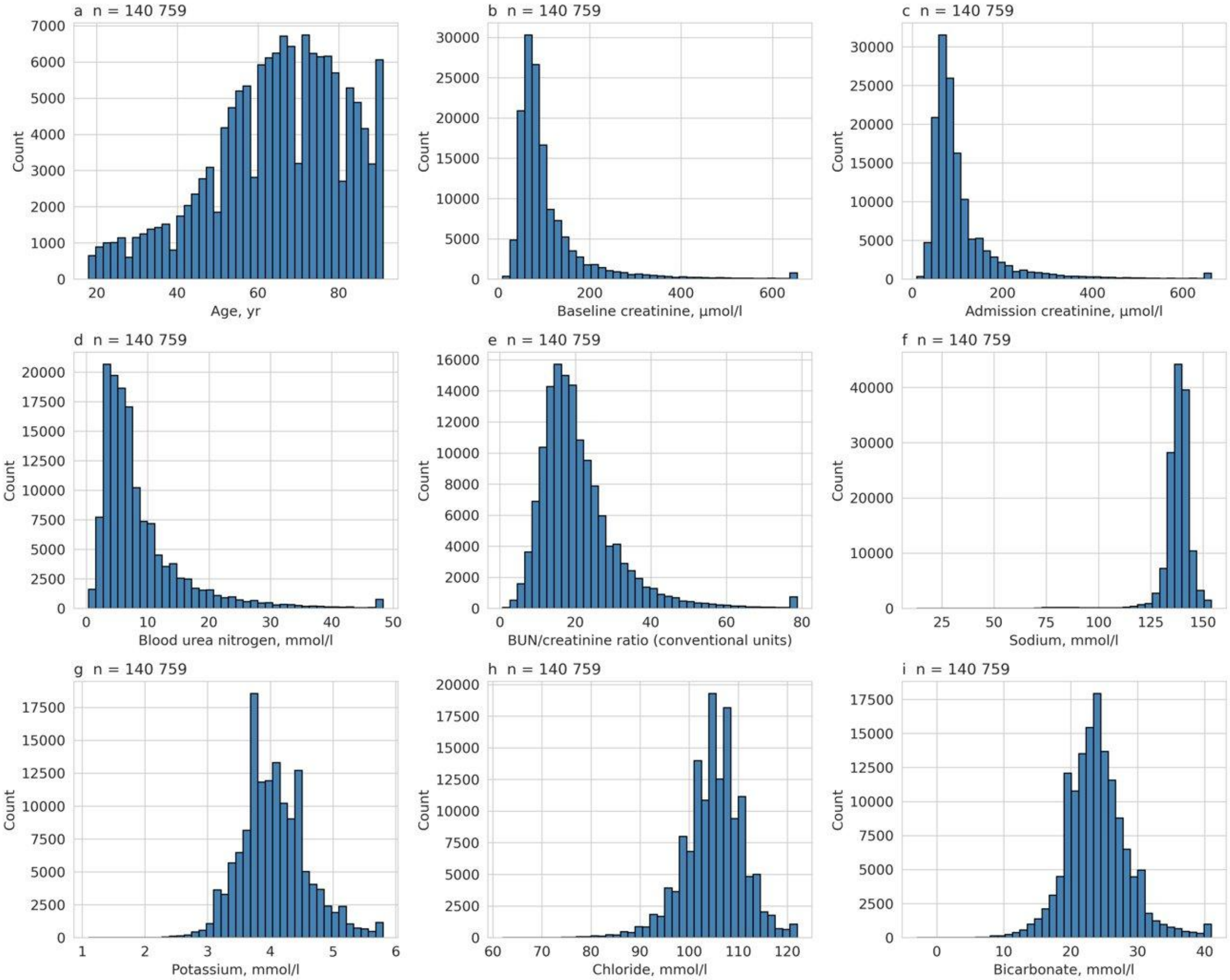


*Supplementary Figure S3. Histograms of the nine continuous predictors in Cohort B (reprodICU full cohort, n=140 759 patients; values from the first 24 hours of the ICU stay). Each panel shows the distribution of one predictor; the upper 0.5% of values is clipped for display. BUN, blood urea nitrogen.*

### S4. Decoding, checkpoints and tokenization

Decoding. All results use greedy decoding (do_sample=False) and store P(yes) at the first answer token. The first version of this work evaluated Qwen2.5 with its default generation configuration, which samples at random (temperature 0.7); these sampled results are not reported. Checkpoints. All reported adapters are the final adapters after three epochs; no evaluation data were used during training.

Tokenization (TinyLlama). During training, prompts were tokenized without special tokens; at inference, the tokenizer default added a beginning-of-sequence token for TinyLlama (Qwen2.5 and SmolLM2 add none). Inference was therefore repeated without it (run_lm3.sh); with versus without the token: 10 000-patient sample: AUC 0.718 vs 0.719, true/false positives 0/0 vs 0/0, correlation of P(yes) 0.997; Full Cohort B: AUC 0.722 vs 0.722, true/false positives 545/371 vs 569/386, correlation of P(yes) 0.999; Cohort A: AUC 0.721 vs 0.722, true/false positives 4/9 vs 4/11, correlation of P(yes) 0.999. The mismatch did not affect the results; the manuscript reports the original inference.

### S5. Tuned and untuned comparator models in Cohort B

Main analysis (tuned): logistic regression with log-transformed creatinine, BUN and BUN-to-creatinine ratio, cubic B-splines (four knots at quantiles) for every continuous predictor, standardization and L2 penalty (C=1); XGBoost and random forest tuned by randomized search (20 and 10 candidate settings) with three-fold cross-validation on the training set only (AUC). Selected settings: B10k, XGBoost: subsample=0.7, n_estimators=400, min_child_weight=5, max_depth=4, learning_rate=0.02, colsample_bytree=1.0; B10k, Random forest: n_estimators=300, min_samples_leaf=5, max_features=sqrt, max_depth=8; Bfull, XGBoost: subsample=0.85, n_estimators=800, min_child_weight=20, max_depth=2, learning_rate=0.1, colsample_bytree=1.0; Bfull, Random forest: n_estimators=300, min_samples_leaf=50, max_features=sqrt, max_depth=None. Reference (untuned): logistic regression with linear terms and the fixed settings used in Cohort A and the simulation (XGBoost 200 trees, depth 4, learning rate 0.1; random forest 300 trees, depth 8).

**Supplementary Table S1. Classical models in Cohort B, tuned versus untuned.**

| Cohort | Model | AUC, tuned / untuned | PR-AUC, tuned / untuned | Brier score, tuned / untuned | Calibration slope, tuned / untuned |
| --- | --- | --- | --- | --- | --- |
| 10 000-patient sample | Logistic regression | 0.708 / 0.687 | 0.347 / 0.337 | 0.126 / 0.129 | 0.97 / 1.05 |
| 10 000-patient sample | XGBoost | 0.708 / 0.708 | 0.335 / 0.338 | 0.127 / 0.128 | 0.98 / 0.84 |
| 10 000-patient sample | Random forest | 0.693 / 0.695 | 0.332 / 0.338 | 0.128 / 0.128 | 1.04 / 1.05 |
| Full cohort | Logistic regression | 0.701 / 0.675 | 0.354 / 0.336 | 0.126 / 0.129 | 0.97 / 0.95 |
| Full cohort | XGBoost | 0.720 / 0.719 | 0.371 / 0.370 | 0.125 / 0.125 | 1.02 / 1.03 |
| Full cohort | Random forest | 0.707 / 0.696 | 0.355 / 0.345 | 0.126 / 0.127 | 1.04 / 1.07 |

*Evaluation sets: 10 000-patient sample n=2 000 (334 AKI events); full cohort n=28 152 (4 706 AKI events). AUC, area under the receiver operating characteristic curve; PR-AUC, area under the precision-recall curve.*

### S6. Training and evaluation sets

**Supplementary Table S2. Characteristics of the training and evaluation sets in Cohort A and the full Cohort B.**

| Characteristic | Training set | Evaluation set |
|---|---|---|
| Cohort A | n=240 | n=60 |
| Age, years, median (IQR) | 75 (64–84) | 71 (63–82) |
| Female sex, n (%) | 120 (50.0%) | 26 (43.3%) |
| Height, m, median (IQR) | 1.68 (1.61–1.75) | 1.70 (1.60–1.78) |
| Weight, kg, median (IQR) | 79 (65–90) | 82 (69–90) |
| Systolic blood pressure, mmHg, median (IQR) | 140 (121–155) | 136 (120–151) |
| Diastolic blood pressure, mmHg, median (IQR) | 80 (69–90) | 80 (69–89) |
| Heart rate, beats/min, median (IQR) | 88 (76–101) | 80 (72–96) |
| Oxygen saturation, %, median (IQR) | 97 (95–99) | 98 (95–99) |
| Respiratory rate, breaths/min, median (IQR) | 18 (16–20) | 17 (15–18) |
| Heart failure, n (%) | 47 (19.6%) | 13 (22.0%) |
| Known CKD, n (%) | 43 (17.9%) | 11 (18.3%) |
| Arterial hypertension, n (%) | 129 (53.8%) | 38 (63.3%) |
| Diabetes mellitus, n (%) | 60 (25.0%) | 18 (30.0%) |
| Blood gas pH, median (IQR) | 7.40 (7.37–7.46) | 7.43 (7.38–7.45) |
| pO2, mmHg, median (IQR) | 42 (27–55) | 50 (28–64) |
| pCO2, mmHg, median (IQR) | 40 (34–44) | 37 (32–43) |
| Bicarbonate (blood gas), mmol/l, median (IQR) | 24 (22–26) | 23 (21–27) |
| Haemoglobin, g/l, median (IQR) | 132 (115–146) | 128 (116–144) |
| C-reactive protein, mg/l, median (IQR) | 12 (3–55) | 14 (4–47) |
| eGFR at admission (CKD-EPI 2021), ml/min per 1.73 $m^2$, median (IQR) | 66 (48–89) | 65 (48–86) |
| AKI, n (%) | 26 (10.8%) | 6 (10.0%) |
| Cohort B (full) | n=112 607 | n=28 152 |
| Age, years, median (IQR) | 66 (54–77) | 67 (55–78) |
| Female sex, n (%) | 50 914 (45.2%) | 12 787 (45.4%) |
| Baseline creatinine, µmol/l, median (IQR) | 81 (62–115) | 81 (62–117) |
| Admission creatinine, µmol/l, median (IQR) | 81 (62–116) | 81 (62–118) |
| Blood urea nitrogen, mmol/l, median (IQR) | 6.43 (4.28–10.35) | 6.43 (4.28–10.35) |
| BUN-to-creatinine ratio (conventional units), median (IQR) | 19 (14–25) | 19 (14–25) |
| Sodium, mmol/l, median (IQR) | 138 (136–141) | 138 (136–141) |
| Potassium, mmol/l, median (IQR) | 4.00 (3.70–4.40) | 4.00 (3.70–4.40) |
| Chloride, mmol/l, median (IQR) | 105 (101–108) | 105 (101–108) |
| Bicarbonate, mmol/l, median (IQR) | 24 (21–26) | 24 (21–26) |
| AKI, n (%) | 18 823 (16.7%) | 4 706 (16.7%) |

*Stratified random 80/20 split (seed 42). Continuous variables are median (interquartile range); no statistical tests were performed because the split was random. Cohort A percentages refer to patients with non-missing values. Cohort B: values from the first 24 hours of the ICU stay; creatinine and blood urea nitrogen in SI units.*

### S7. Calibration, Brier score and PR-AUC

**Supplementary Table S3. Calibration of the language models (raw and Platt-recalibrated probability of “yes”) and of the classical models in Cohort B.**

| Cohort | Model | Score | AUC | PR-AUC | Brier score | Calibration intercept | Calibration slope | Mean predicted risk, % (observed, %) |
|---|---|---|---|---|---|---|---|---|
| Full cohort | TinyLlama-1.1B | P(yes), raw | 0.722 | 0.376 | 0.124 | 0.05 | 0.96 | 16.2 (16.7) |
| Full cohort | TinyLlama-1.1B | P(yes), recalibrated | 0.722 | 0.376 | 0.124 | -0.00 | 0.93 | 16.8 (16.7) |
| Full cohort | Qwen2.5-1.5B | P(yes), raw | 0.721 | 0.378 | 0.124 | 0.02 | 0.96 | 16.5 (16.7) |
| Full cohort | Qwen2.5-1.5B | P(yes), recalibrated | 0.721 | 0.378 | 0.124 | -0.00 | 0.94 | 16.7 (16.7) |
| Full cohort | SmolLM2-1.7B | P(yes), raw | 0.719 | 0.376 | 0.124 | 0.02 | 0.96 | 16.4 (16.7) |
| Full cohort | SmolLM2-1.7B | P(yes), recalibrated | 0.719 | 0.376 | 0.124 | -0.00 | 0.94 | 16.8 (16.7) |
| Full cohort | Logistic regression | predicted probability | 0.701 | 0.354 | 0.126 | -0.00 | 0.97 | 16.8 (16.7) |
| Full cohort | XGBoost | predicted probability | 0.720 | 0.371 | 0.125 | -0.00 | 1.02 | 16.7 (16.7) |
| Full cohort | Random forest | predicted probability | 0.707 | 0.355 | 0.126 | -0.00 | 1.04 | 16.8 (16.7) |
| 10 000-patient sample | TinyLlama-1.1B | P(yes), raw | 0.718 | 0.345 | 0.127 | 0.11 | 1.19 | 15.3 (16.7) |
| 10 000-patient sample | TinyLlama-1.1B | P(yes), recalibrated | 0.718 | 0.345 | 0.126 | -0.01 | 1.07 | 16.8 (16.7) |
| 10 000-patient sample | Qwen2.5-1.5B | P(yes), raw | 0.711 | 0.366 | 0.126 | 0.22 | 1.04 | 14.1 (16.7) |
| 10 000-patient sample | Qwen2.5-1.5B | P(yes), recalibrated | 0.711 | 0.366 | 0.125 | -0.03 | 1.04 | 17.0 (16.7) |
| 10 000-patient sample | SmolLM2-1.7B | P(yes), raw | 0.684 | 0.284 | 0.132 | 0.23 | 1.15 | 13.9 (16.7) |
| 10 000-patient sample | SmolLM2-1.7B | P(yes), recalibrated | 0.684 | 0.284 | 0.131 | -0.01 | 1.13 | 16.9 (16.7) |
| 10 000-patient sample | Logistic regression | predicted probability | 0.708 | 0.347 | 0.126 | -0.04 | 0.97 | 17.2 (16.7) |
| 10 000-patient sample | XGBoost | predicted probability | 0.708 | 0.335 | 0.127 | -0.03 | 0.98 | 17.1 (16.7) |
| 10 000-patient sample | Random forest | predicted probability | 0.693 | 0.332 | 0.128 | -0.03 | 1.04 | 17.1 (16.7) |

*Calibration intercept (calibration-in-the-large, logistic model with the logit of the score as offset) and slope (logistic regression of the outcome on the logit of the score); ideal values 0 and 1. Recalibration: Platt scaling fitted on the training-set P(yes) of the same adapter and applied unchanged to the evaluation set. P(yes) normalized over the tokens “yes” and “no”.*

### S8. Run-to-run variation

**Supplementary Table S4. Qwen2.5-1.5B on the full Cohort B, trained with three random seeds.**

| Seed | AUC | PR-AUC | Generated answer: sensitivity / specificity / PPV, % | Cut-off at the training event rate: sensitivity / specificity / PPV, % |
|---|---|---|---|---|
| 42 | 0.721 | 0.378 | 11.4 / 98.4 / 58.6 | 60.5 / 71.8 / 30.1 |
| 43 | 0.722 | 0.377 | 11.6 / 98.5 / 60.2 | 60.9 / 71.5 / 30.0 |
| 44 | 0.720 | 0.378 | 11.4 / 98.4 / 58.6 | 63.0 / 69.3 / 29.2 |

*The seed sets the LoRA initialization, the dropout and the order of the training data; data split and hyperparameters are identical. Evaluation set n=28 152 (4 706 AKI events).*

### S9. Performance by sex and age group

**Supplementary Table S5. Discrimination, sensitivity and positive predictive value by sex and age group in the full Cohort B.**

| Subgroup | n (AKI events) | Model | AUC (95% CI) | Sensitivity, % | PPV, % |
|---|---|---|---|---|---|
| Female | 12 787 (2 044) | TinyLlama-1.1B | 0.730 (0.718–0.741) | 58.2 | 30.5 |
| Female | 12 787 (2 044) | Qwen2.5-1.5B | 0.729 (0.717–0.741) | 59.0 | 30.4 |
| Female | 12 787 (2 044) | SmolLM2-1.7B | 0.728 (0.716–0.740) | 58.6 | 30.4 |
| Female | 12 787 (2 044) | Logistic regression | 0.711 (0.698–0.722) | 59.7 | 30.1 |
| Female | 12 787 (2 044) | XGBoost | 0.728 (0.716–0.739) | 60.6 | 29.4 |
| Female | 12 787 (2 044) | Random forest | 0.713 (0.701–0.724) | 61.5 | 27.9 |
| Male | 15 365 (2 662) | TinyLlama-1.1B | 0.715 (0.704–0.726) | 61.1 | 30.0 |
| Male | 15 365 (2 662) | Qwen2.5-1.5B | 0.714 (0.703–0.726) | 61.7 | 29.8 |
| Male | 15 365 (2 662) | SmolLM2-1.7B | 0.712 (0.700–0.723) | 61.7 | 29.8 |
| Male | 15 365 (2 662) | Logistic regression | 0.693 (0.681–0.704) | 63.2 | 28.5 |
| Male | 15 365 (2 662) | XGBoost | 0.713 (0.701–0.724) | 66.0 | 28.8 |
| Male | 15 365 (2 662) | Random forest | 0.701 (0.690–0.713) | 65.6 | 28.0 |
| Age <65 years | 12 618 (1 817) | TinyLlama-1.1B | 0.736 (0.722–0.749) | 53.2 | 32.3 |
| Age <65 years | 12 618 (1 817) | Qwen2.5-1.5B | 0.735 (0.722–0.748) | 54.3 | 31.8 |
| Age <65 years | 12 618 (1 817) | SmolLM2-1.7B | 0.733 (0.719–0.746) | 53.3 | 32.0 |
| Age <65 years | 12 618 (1 817) | Logistic regression | 0.718 (0.704–0.732) | 52.6 | 32.1 |
| Age <65 years | 12 618 (1 817) | XGBoost | 0.737 (0.724–0.749) | 56.0 | 31.3 |
| Age <65 years | 12 618 (1 817) | Random forest | 0.726 (0.712–0.739) | 53.9 | 30.3 |
| Age ≥65 years | 15 534 (2 889) | TinyLlama-1.1B | 0.702 (0.692–0.713) | 64.0 | 29.2 |
| Age ≥65 years | 15 534 (2 889) | Qwen2.5-1.5B | 0.702 (0.692–0.713) | 64.5 | 29.2 |
| Age ≥65 years | 15 534 (2 889) | SmolLM2-1.7B | 0.700 (0.689–0.711) | 64.8 | 29.1 |
| Age ≥65 years | 15 534 (2 889) | Logistic regression | 0.677 (0.666–0.688) | 67.4 | 27.9 |
| Age ≥65 years | 15 534 (2 889) | XGBoost | 0.698 (0.687–0.709) | 68.5 | 28.0 |
| Age ≥65 years | 15 534 (2 889) | Random forest | 0.683 (0.671–0.694) | 70.0 | 27.0 |

*Evaluation set of the full Cohort B (n=28 152; 4 706 AKI events); models trained on the whole training set. Language models: probability of “yes”. Sensitivity and positive predictive value (PPV) at a cut-off equal to the event rate of the training data. AUC confidence intervals by percentile bootstrap within each subgroup (2 000 resamples, seed 2026). Sex as recorded in the health records.*

### S10. Cut-offs in the validation analyses

**Supplementary Table S6. Qwen2.5-1.5B and the classical models at the training event rate in the validation analyses.**

| Analysis | Training → test | Model | Cut-off | TP/FP | Sensitivity, % (95% CI) | Specificity, % | PPV, % (95% CI) |
|---|---|---|---|---|---|---|---|
| Enrichment to 20% | All sites, enriched (20%) → All sites | Qwen2.5-1.5B | 0.200 | 2 958/7 142 | 62.9 (61.5–64.2) | 69.5 | 29.3 (28.4–30.2) |
| Enrichment to 20% | All sites, enriched (20%) → All sites | Logistic regression | 0.200 | 2 897/7 000 | 61.6 (60.2–62.9) | 70.1 | 29.3 (28.4–30.2) |
| Enrichment to 20% | All sites, enriched (20%) → All sites | XGBoost | 0.200 | 2 960/7 277 | 62.9 (61.5–64.3) | 69.0 | 28.9 (28.0–29.8) |
| Enrichment to 20% | All sites, enriched (20%) → All sites | Random forest | 0.200 | 2 982/7 717 | 63.4 (62.0–64.7) | 67.1 | 27.9 (27.0–28.7) |
| Leave one database out | MIMIC → MIMIC | Qwen2.5-1.5B | 0.190 | 1 255/2 765 | 65.6 (63.5–67.7) | 66.3 | 31.2 (29.8–32.7) |
| Leave one database out | MIMIC → MIMIC | Logistic regression | 0.190 | 1 204/2 790 | 63.0 (60.8–65.1) | 66.0 | 30.1 (28.7–31.6) |
| Leave one database out | MIMIC → MIMIC | XGBoost | 0.190 | 1 252/2 731 | 65.5 (63.3–67.6) | 66.7 | 31.4 (30.0–32.9) |
| Leave one database out | MIMIC → MIMIC | Random forest | 0.190 | 1 268/2 936 | 66.3 (64.2–68.4) | 64.2 | 30.2 (28.8–31.6) |
| Leave one database out | MIMIC → eICU-CRD | Qwen2.5-1.5B | 0.190 | 1 926/6 147 | 68.9 (67.2–70.6) | 59.7 | 23.9 (22.9–24.8) |
| Leave one database out | MIMIC → eICU-CRD | Logistic regression | 0.190 | 1 888/5 767 | 67.6 (65.8–69.3) | 62.2 | 24.7 (23.7–25.6) |
| Leave one database out | MIMIC → eICU-CRD | XGBoost | 0.190 | 1 965/6 579 | 70.3 (68.6–72.0) | 56.9 | 23.0 (22.1–23.9) |
| Leave one database out | MIMIC → eICU-CRD | Random forest | 0.190 | 1 877/6 077 | 67.2 (65.4–68.9) | 60.1 | 23.6 (22.7–24.5) |
| Leave one database out | eICU-CRD → MIMIC | Qwen2.5-1.5B | 0.155 | 1 147/2 380 | 60.0 (57.8–62.2) | 71.0 | 32.5 (31.0–34.1) |
| Leave one database out | eICU-CRD → MIMIC | Logistic regression | 0.155 | 922/1 884 | 48.2 (46.0–50.5) | 77.0 | 32.9 (31.1–34.6) |
| Leave one database out | eICU-CRD → MIMIC | XGBoost | 0.155 | 1 097/2 292 | 57.4 (55.1–59.6) | 72.0 | 32.4 (30.8–34.0) |
| Leave one database out | eICU-CRD → MIMIC | Random forest | 0.155 | 974/2 235 | 50.9 (48.7–53.2) | 72.7 | 30.4 (28.8–32.0) |
| Leave one database out | eICU-CRD → eICU-CRD | Qwen2.5-1.5B | 0.155 | 1 725/4 398 | 61.7 (59.9–63.5) | 71.2 | 28.2 (27.1–29.3) |
| Leave one database out | eICU-CRD → eICU-CRD | Logistic regression | 0.155 | 1 656/4 196 | 59.3 (57.4–61.1) | 72.5 | 28.3 (27.2–29.5) |
| Leave one database out | eICU-CRD → eICU-CRD | XGBoost | 0.155 | 1 724/4 475 | 61.7 (59.9–63.5) | 70.7 | 27.8 (26.7–28.9) |
| Leave one database out | eICU-CRD → eICU-CRD | Random forest | 0.155 | 1 722/4 712 | 61.6 (59.8–63.4) | 69.1 | 26.8 (25.7–27.9) |

*Cut-off: event rate of the training data, applied unchanged to the test data. MIMIC comprises MIMIC-III and MIMIC-IV. Classical models: spline logistic regression and XGBoost and random forest with the settings tuned on the full Cohort B. FP, false positives; PPV, positive predictive value; TP, true positives.*
