## Supplementary material for "Fine-Tuned Language Models Predicting Acute Kidney Injury from Structured Data": TRIPOD-AI Checklist

| Section/Topic | Item | Development / evaluation[1] | Checklist item | Reported on page |
|---|---|---|---|---|
| **TITLE** | | | | |
| *Title* | 1 | D;E | Identify the study as developing or evaluating the performance of a multivariable prediction model, the target population, and the outcome to be predicted | p. 1 (Title). The title names the models, the data and the outcome; the target population and the development and evaluation design are given in the abstract. |
| **ABSTRACT** | | | | |
| *Abstract* | 2 | D;E | See TRIPOD+AI for Abstracts checklist | p. 2 (Abstract); TRIPOD+AI for Abstracts checklist appended |
| **INTRODUCTION** | | | | |
| *Background* | 3a | D;E | Explain the healthcare context (including whether diagnostic or prognostic) and rationale for developing or evaluating the prediction model, including references to existing models | p. 3 (Introduction) |
| | 3b | D;E | Describe the target population and the intended purpose of the prediction model in the context of the care pathway, including its intended users (e.g., healthcare professionals, patients, public) | p. 3 (Introduction, paragraphs 1–2). The intended purpose is the identification of patients at risk of AKI; specific users and the place in the care pathway are not specified because the study is a methodological evaluation. |
| | 3c | D;E | Describe any known health inequalities between sociodemographic groups | Known health inequalities in AKI are not described in the Introduction; performance by sex and age group is reported (Supplementary Table S5). |
| *Objectives* | 4 | D;E | Specify the study objectives, including whether the study describes the development or validation of a prediction model (or both) | p. 3 (Introduction, last paragraph) |
| **METHODS** | | | | |
| *Data* | 5a | D;E | Describe the sources of data separately for the development and evaluation datasets (e.g., randomised trial, cohort, routine care or registry data), the rationale for using these data, and representativeness of the data | pp. 6, 23 (Methods: Cohort A, single-centre emergency admissions; Cohort B, three US intensive care databases; limitations). |
| | 5b | D;E | Specify the dates of the collected participant data, including start and end of participant accrual; and, if applicable, end of follow-up | p. 6 (Cohort A: January 2024; Cohort B: admission years of MIMIC-III, MIMIC-IV and eICU-CRD) |
| *Participants* | 6a | D;E | Specify key elements of the study setting (e.g., primary care, secondary care, general population) including the number and location of centres | pp. 6, 8 (Cohort A: one centre; Cohort B: 208 US hospitals [eICU-CRD] and one hospital [MIMIC-III and MIMIC-IV]); Table 5 note |
| | 6b | D;E | Describe the eligibility criteria for study participants | p. 6 (exclusion criteria of both cohorts); Supplementary Figure S1 |
| | 6c | D;E | Give details of any treatments received, and how they were handled during model development or evaluation, if relevant | p. 7 (Methods: treatments not considered) |
| *Data preparation* | 7 | D;E | Describe any data pre-processing and quality checking, including whether this was similar across relevant sociodemographic groups | p. 6 (missing values, implausible values, text serialization); Supplementary Methods S2.6 (identical processing for all patients) |
| *Outcome* | 8a | D;E | Clearly define the outcome that is being predicted and the time horizon, including how and when assessed, the rationale for choosing this outcome, and whether the method of outcome assessment is consistent across sociodemographic groups | p. 6 (KDIGO creatinine criteria, time horizon); Supplementary Methods S2.6 (identical rules for all patients) |
| | 8b | D;E | If outcome assessment requires subjective interpretation, describe the qualifications and demographic characteristics of the outcome assessors | p. 6 (Cohort A: one physician of the study team) |
| | 8c | D;E | Report any actions to blind assessment of the outcome to be predicted | p. 6 (Cohort A: assessor not blinded to the predictors; Cohort B: algorithmic outcome) |
| *Predictors* | 9a | D | Describe the choice of initial predictors (e.g., literature, previous models, all available predictors) and any pre-selection of predictors before model building | pp. 6, 7 (routinely recorded variables available in all data sources) |
| | 9b | D;E | Clearly define all predictors, including how and when they were measured (and any actions to blind assessment of predictors for the outcome and other predictors) | pp. 6, 7 (predictor definitions, first 24 h of the ICU stay); Table 1 |
| | 9c | D;E | If predictor measurement requires subjective interpretation, describe the qualifications and demographic characteristics of the predictor assessors | Not applicable (objective measurements) |
| *Sample size* | 10 | D;E | Explain how the study size was arrived at (separately for development and evaluation), and justify that the study size was sufficient to answer the research question. Include details of any sample size calculation | pp. 8, 23 (all eligible patients; no formal calculation; Cohort A small relative to recommendations) |
| *Missing data* | 11 | D;E | Describe how missing data were handled. Provide reasons for omitting any data | p. 6 (Cohort A: “not available” / median imputation with indicators; Cohort B: complete cases); Table 1 |

[1] D=items relevant only to the development of a prediction model; E=items relating solely to the evaluation of a prediction model; D;E=items applicable to both the development and evaluation of a prediction model

| | | | | |
|---|---|---|---|---|
| *Analytical methods* | 12a | D | Describe how the data were used (e.g., for development and evaluation of model performance) in the analysis, including whether the data were partitioned, considering any sample size requirements | p. 8 (stratified 80/20 split; additional validation analyses) |
| | 12b | D | Depending on the type of model, describe how predictors were handled in the analyses (functional form, rescaling, transformation, or any standardisation). | p. 7 (text serialization; log transforms and B-splines for logistic regression) |
| | 12c | D | Specify the type of model, rationale[2], all model-building steps, including any hyperparameter tuning, and method for internal validation | p. 7 (Language models and fine-tuning; Comparator models); Supplementary Methods S2.3 |
| | 12d | D;E | Describe if and how any heterogeneity in estimates of model parameter values and model performance was handled and quantified across clusters (e.g., hospitals, countries). See TRIPOD-Cluster for additional considerations[3] | p. 8 (leave-one-database-out validation). Heterogeneity across individual hospitals was not examined. |
| | 12e | D;E | Specify all measures and plots used (and their rationale) to evaluate model performance (e.g., discrimination, calibration, clinical utility) and, if relevant, to compare multiple models | p. 9 (Statistical analysis) |
| | 12f | E | Describe any model updating (e.g., recalibration) arising from the model evaluation, either overall or for particular sociodemographic groups or settings | p. 9 (Platt recalibration) |
| | 12g | E | For model evaluation, describe how the model predictions were calculated (e.g., formula, code, object, application programming interface) | p. 7 (greedy decoding; P(yes) at first answer token); Data Sharing Statement (code repository); Supplementary Methods S2.2 |
| *Class imbalance* | 13 | D;E | If class imbalance methods were used, state why and how this was done, and any subsequent methods to recalibrate the model or the model predictions | pp. 7, 8 (oversampling in Cohort A; prevalence enrichment) |
| *Fairness* | 14 | D;E | Describe any approaches that were used to address model fairness and their rationale | p. 9 (Statistical analysis: performance by sex and age group); no fairness-specific methods were applied |
| *Model output* | 15 | D | Specify the output of the prediction model (e.g., probabilities, classification). Provide details and rationale for any classification and how the thresholds were identified | pp. 7, 9 (generated answer, P(yes); cut-offs at the training event rate and Youden index) |
| *Training versus evaluation* | 16 | D;E | Identify any differences between the development and evaluation data in healthcare setting, eligibility criteria, outcome, and predictors | pp. 6, 23 (differences between cohorts in setting, baseline and outcome definition) |
| *Ethical approval* | 17 | D;E | Name the institutional research board or ethics committee that approved the study and describe the participant-informed consent or the ethics committee waiver of informed consent | p. 4 (ethics committee of the county of Brandenburg, 2026-16-BO-ff; consent waived) |
| **OPEN SCIENCE** | | | | |
| *Funding* | 18a | D;E | Give the source of funding and the role of the funders for the present study | p. 24 (Funding) |
| *Conflicts of interest* | 18b | D;E | Declare any conflicts of interest and financial disclosures for all authors | p. 23 (Disclosure) |
| *Protocol* | 18c | D;E | Indicate where the study protocol can be accessed or state that a protocol was not prepared | p. 4 (no protocol) |
| *Registration* | 18d | D;E | Provide registration information for the study, including register name and registration number, or state that the study was not registered | p. 4 (not registered) |
| *Data sharing* | 18e | D;E | Provide details of the availability of the study data | p. 24 (Data Sharing Statement) |
| *Code sharing* | 18f | D;E | Provide details of the availability of the analytical code[4] | p. 24 (Data Sharing Statement: GitHub repository); Supplementary Methods S1 |
| **PATIENT & PUBLIC INVOLVEMENT** | | | | |
| *Patient & Public Involvement* | 19 | D;E | Provide details of any patient and public involvement during the design, conduct, reporting, interpretation, or dissemination of the study or state no involvement. | p. 4 (no patient or public involvement) |
| **RESULTS** | | | | |
| *Participants* | 20a | D;E | Describe the flow of participants through the study, including the number of participants with and without the outcome and, if applicable, a summary of the follow-up time. A diagram may be helpful. | pp. 6, 10 (Methods: exclusion criteria; Study cohorts: 300 of 490 screened patients, events in training and evaluation sets); Supplementary Figure S1 (participant flow, a: Cohort A, b: Cohort B) |
| | 20b | D;E | Report the characteristics overall and, where applicable, for each data source or setting, including the key dates, key predictors (including demographics), treatments received, sample size, number of outcome events, follow-up time, and amount of missing data. A table may be helpful. Report any differences across key demographic groups. | pp. 6, 10 (Study cohorts; Table 1; key dates in Methods); treatments not recorded |

[2] Separately for all model building approaches.

[3] TRIPOD-Cluster is a checklist of reporting recommendations for studies developing or validating models that explicitly account for clustering or explore heterogeneity in model performance (eg, at different hospitals or centres). Debray et al, BMJ 2023; 380: e071018 [DOI: 10.1136/bmj-2022-071018]

[4] This relates to the analysis code, for example, any data cleaning, feature engineering, model building, evaluation.

| | | | | |
|---|---|---|---|---|
| | 20c | E | For model evaluation, show a comparison with the development data of the distribution of important predictors (demographics, predictors, and outcome). | p. 10 (Study cohorts); Supplementary Table S2 |
| *Model development* | 21 | D;E | Specify the number of participants and outcome events in each analysis (e.g., for model development, hyperparameter tuning, model evaluation) | Tables 2–5; p. 7 (three-fold cross-validation for tuning) |
| *Model specification* | 22 | D | Provide details of the full prediction model (e.g., formula, code, object, application programming interface) to allow predictions in new individuals and to enable third-party evaluation and implementation, including any restrictions to access or re-use (e.g., freely available, proprietary)[5] | p. 24 (Data Sharing Statement: code on GitHub; adapters on PhysioNet / on request) |
| *Model performance* | 23a | D;E | Report model performance estimates with confidence intervals, including for any key subgroups (e.g., sociodemographic). Consider plots to aid presentation. | Tables 2–5; Figures 2–6; p. 12 (Results); Supplementary Table S5 (AUC with 95% CI, sensitivity and PPV by sex and age group) |
| | 23b | D;E | If examined, report results of any heterogeneity in model performance across clusters. See TRIPOD Cluster for additional details[3]. | p. 20 (leave-one-database-out); Table 5; Figure 6 |
| *Model updating* | 24 | E | Report the results from any model updating, including the updated model and subsequent performance | p. 12 (Platt recalibration); Figure 4a; Supplementary Table S3 |
| **DISCUSSION** | | | | |
| *Interpretation* | 25 | D;E | Give an overall interpretation of the main results, including issues of fairness in the context of the objectives and previous studies | p. 22 (Discussion, including subgroups of sex and age) |
| *Limitations* | 26 | D;E | Discuss any limitations of the study (such as a non-representative sample, sample size, overfitting, missing data) and their effects on any biases, statistical uncertainty, and generalizability | p. 23 (Discussion, limitations) |
| *Usability of the model in the context of current care* | 27a | D | Describe how poor quality or unavailable input data (e.g., predictor values) should be assessed and handled when implementing the prediction model | Supplementary Methods S2.6 (complete, plausibility-checked inputs required; missing inputs not evaluated in Cohort B) |
| | 27b | D | Specify whether users will be required to interact in the handling of the input data or use of the model, and what level of expertise is required of users | p. 23 (threshold chosen locally); Supplementary Methods S2.6 (no user interaction; technical expertise for deployment, recalibration and cut-off) |
| | 27c | D;E | Discuss any next steps for future research, with a specific view to applicability and generalizability of the model | p. 23 (Discussion, last paragraph) |

From: Collins GS, Moons KGM, Dhiman P, et al. *BMJ* 2024;385:e078378. doi:10.1136/bmj-2023-078378

[5] This relates to the code to implement the model to get estimates of risk for a new individual.
