## Supplementary material for "Fine-Tuned Language Models Predicting Acute Kidney Injury from Structured Data": TRIPOD-AI Abstract Checklist

### TRIPOD+AI for Abstracts checklist

From: Collins GS, Moons KGM, Dhiman P, et al. BMJ 2024;385:e078378 (table 3). doi:10.1136/bmj-2023-078378. Abstract on page 2 of the manuscript (250 words, journal limit 250).

| Section | Item | Checklist item | Reported in abstract |
| --- | --- | --- | --- |
| Title | 1 | Identify the study as developing or evaluating the performance of a multivariable prediction model, the target population, and the outcome to be predicted | Models, data and outcome named; the target population is given in the abstract, not in the title |
| Background | 2 | Provide a brief explanation of the healthcare context and rationale for developing or evaluating the performance of all models | Yes (Introduction: privacy-preserving local prediction; performance unclear) |
| Objectives | 3 | Specify the study objectives, including whether the study describes model development, evaluation, or both | Evaluation: fine-tuning of language models and comparison with classical models |
| Methods | 4 | Describe the sources of data | Yes (hospital cohort; ICU cohort from MIMIC-III, MIMIC-IV and eICU-CRD) |
| Methods | 5 | Describe the eligibility criteria and setting where the data were collected | Setting given (hospital, intensive care); eligibility criteria in the main text only (word limit) |
| Methods | 6 | Specify the outcome to be predicted by the model, including time horizon of predictions in case of prognostic models | Cohort B: KDIGO creatinine criteria, prediction at 24 h, outcome to day 7; Cohort A time horizon in the main text only |
| Methods | 7 | Specify the type of model, a summary of the model-building steps, and the method for internal validation | Models and comparators named; the held-out evaluation set is described in the main text only |
| Methods | 8 | Specify the measures used to assess model performance (eg, discrimination, calibration, clinical utility) | Yes (AUC, calibration, net benefit, sensitivity, positive predictive value) |
| Results | 9 | Report the number of participants and outcome events | Yes (n=300, AKI 10.7%; n=140 759, AKI 16.7%; 1 338 training events) |
| Results | 10 | Summarise the predictors in the final model | “Structured data”; the predictors are listed in the main text only (word limit) |
| Results | 11 | Report model performance estimates (with confidence intervals) | Yes (AUC with 95% CI); other measures without CI (word limit) |
| Discussion | 12 | Give an overall interpretation of the main results | Yes (Conclusion) |
| Registration | 13 | Give the registration number and name of the registry or repository | Not applicable: study not registered (stated in Methods); code repository in the Data Sharing Statement |
